# Identifiability of transmission in a within-host malaria model

**DOI:** 10.64898/2026.12.01.26369408

**Authors:** Paola Deniz Galvez, Megan A. Greischar, Omar Saucedo, Lauren M. Childs

## Abstract

Transmission of the most deadly human malaria parasite (*Plasmodium falciparum*) from the human host to the obligate mosquito host requires the development of specialized transmissible sexual forms of the parasite, known as gametocytes. These gametocytes result from the conversion during each developmental cycle of repeatedly replicating asexual parasites during the human blood stage of infection. Because conversion rates are difficult to measure directly, within-host mathematical models are used to estimate them from observations of parasite abundance. However, the accurate biological interpretation and utility of these estimates depend on whether the model and its parameters can be reliably determined from the available data. Here, we assess the structural and practical identifiability of an established model of malaria dynamics and conversion fit to historical data from four patients. The model incorporates asexual parasite wave-specific conversion-rates as well as three forms of mortality: baseline, age-dependent, and asexual-parasite-dependent. To assess identifiability, we apply profile likelihood analysis to the base model of gametocyte dynamics, which includes all three forms of mortality, and Monte Carlo simulations to the base model and simplifications obtained by fixing mortality parameters or removing mortality components. In the base model, the age-dependent and asexual-parasite-dependent mortality parameters were structurally but not practically identifiable via both approaches. However, the baseline mortality rate was structurally and practically identifiable by profile likelihood but did not consistently satisfy the Monte Carlo criterion. Identifiability of conversion-rates varied across patients and parasite waves. Simplifying the mortality formulation in the model increased the number of parameters that were practically identifiable, although some conversion rates remained practically non-identifiable, especially in patients with multiple waves. Despite these parameter-level limitations, model-derived cumulative infectiousness trajectories retained similar overall shapes and final values, suggesting the capacity for robust links across scales despite the lack of practical identifiability. These findings highlight the need to assess practical identifiability before interpreting conversion-rate estimates biologically or using them to inform transmission models.

## Introduction

Malaria, a mosquito-borne infectious disease transmitted between humans through the bites of infected *Anopheles* mosquitoes, remains one of the most severe public health problems worldwide [1]. In 2024, malaria was responsible for an estimated 249 million cases and 608,000 deaths worldwide, with the majority of cases caused by the most deadly human malaria parasite, *Plasmodium falciparum* [1]. The burden of malaria is concentrated in the WHO African Region, where more than 94% of cases and 95% of deaths occur, with nearly 80% of fatalities affecting children under five years old [2, 3]. Thus, there is urgent need for improved understanding of malaria transmission dynamics and effective control strategies.

The life cycle of *Plasmodium falciparum* involves both a vertebrate host and an *Anopheles* mosquito. Within the human host, parasites develop as either asexual parasites or sexual forms known as gametocytes. While asexual parasites are responsible for the clinical symptoms of the disease and replicate approximately every 48 hours inside red blood cells [4], gametocytes are terminally differentiated parasites that are essential for transmission to mosquitoes. Gametocytes undergo a prolonged maturation period of approximately 7–15 days and are thought to sequester in the bone marrow during much of their development, making them difficult to observe directly [5, 6]. Over the course of an infection, asexual parasite densities (asexual parasitemia) can rise and fall repeatedly, forming successive waves of asexual parasitemia.

A key process governing malaria transmission is the commitment of asexual parasites to sexual development. This process is commonly quantified via the *conversion rate*, which represents the proportion of asexual parasites that differentiate into gametocytes during each replication cycle. Because only gametocytes can infect mosquitoes, the conversion rate plays a central role in determining host infectiousness. However, estimating this parameter experimentally is difficult due to the inability to distinguish sexually committed parasites from asexual parasites during early development, the sequestration of maturing gametocytes, and the different time scales associated with asexual replication and gametocyte maturation [7, 8, 6]. Consequently, mathematical models have become an essential tool for estimating gametocyte conversion rates from observed asexual parasite and circulating gametocyte densities [9, 10], and studying malaria transmission dynamics [11].

Mathematical models have long been used to study the malaria dynamics of malaria infection within individual hosts, e.g., [12, 9, 13, 14, 15, 16, 17]. Among these, the partial differential equation model developed by Diebner et al. [9] and later applied by Eichner et al. [10] estimates gametocyte conversion rates from historical malariatherapy data. This framework accounts for gametocyte production, sequestration, and mortality, including mortality components that depend on gametocyte age and asexual parasite density. Estimates derived from this framework have subsequently informed studies of malaria transmission [18, 19, 20]. However, a satisfactory fit to parasite observations does not establish whether those observations reliably constrain the individual conversion-rate and mortality parameters. Assessing this reliability is necessary before interpreting the estimated conversion rates as biologically different or using those estimates to inform transmission models.

Parameter identifiability provides a framework for evaluating the reliability of parameter estimations. Structural identifiability concerns whether model parameters can be uniquely determined from ideal, noise-free observations; whereas, practical identifiability concerns whether the available, finite and noisy data constrain parameter estimates with sufficient precision [21, 22, 23, 24]. When parameters are not identifiable, multiple parameter combinations may produce nearly identical good model outputs, leading to uncertain biological interpretations despite excellent agreement with the observed data. For gametocyte models, this raises the question of whether conversion and mortality can be estimated separately from the available data, and how the representation of mortality affects conversion-rate identifiability.

In this work, we investigate the identifiability of within-host malaria models used to estimate mortality and wave-specific gametocyte conversion-rate parameters. We consider a family of models that differ in their representation of gametocyte mortality and fit each model to longitudinal malariatherapy data from four patients with different numbers of parasite waves. We assess structural and practical identifiability using profile likelihood analysis [24] to the base model, and further evaluate practical identifiability using Monte Carlo simulations with increasing levels of measurement noise to the base model and adaptations obtained by fixing mortality parameters or removing mortality components [23]. These analyses assess how mortality assumptions and observational error affect the reliability of parameter estimation. We also examine whether practical non-identifiability of individual parameters translates into differences in model-derived cumulative infectiousness. Together, these findings provide insight into the reliability of commonly used malaria parameters and conversion-rate estimates and highlight the importance of incorporating identifiability analysis into the interpretation of malaria transmission.

## Materials and methods

### Mathematical model

We consider the within-host model for *Plasmodium falciparum* gametocyte dynamics proposed by Diebner et al. [9] and later applied by Eichner et al. [10]. The model, which we take to be our base model denoted *M*, describes the density of gametocytes as a function of time *t* (day of blood stage infection) and age *a* (day since gametocytes enter into circulating) through the partial differential equation

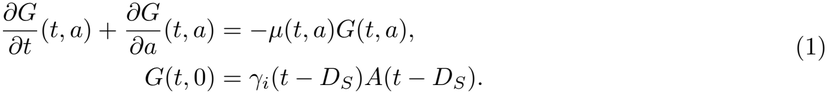

where *G*(*t, a*) denotes the density of gametocytes of age *a* at time *t, µ*(*t, a*) is the mortality of gametocytes of age *a* at time *t, A*(*t*) is the observed asexual parasite density at time *t, γ*_*i*_ is the conversion rate during the *i*th asexual parasite wave, and *D*_*S*_ denotes the length of the sequestration period. The gametocyte mortality function is

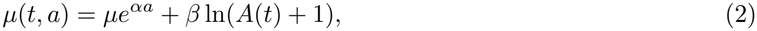

where *µ* is the baseline mortality rate, *α* controls age-dependent mortality, and *β* represents additional mortality associated with asexual parasite density [9]. Although *γ*_*i*_ is formally a probability, we follow the existing literature and refer to it as the conversion rate. The model variables and parameters are summarized in Table 1.

**Table 1:**
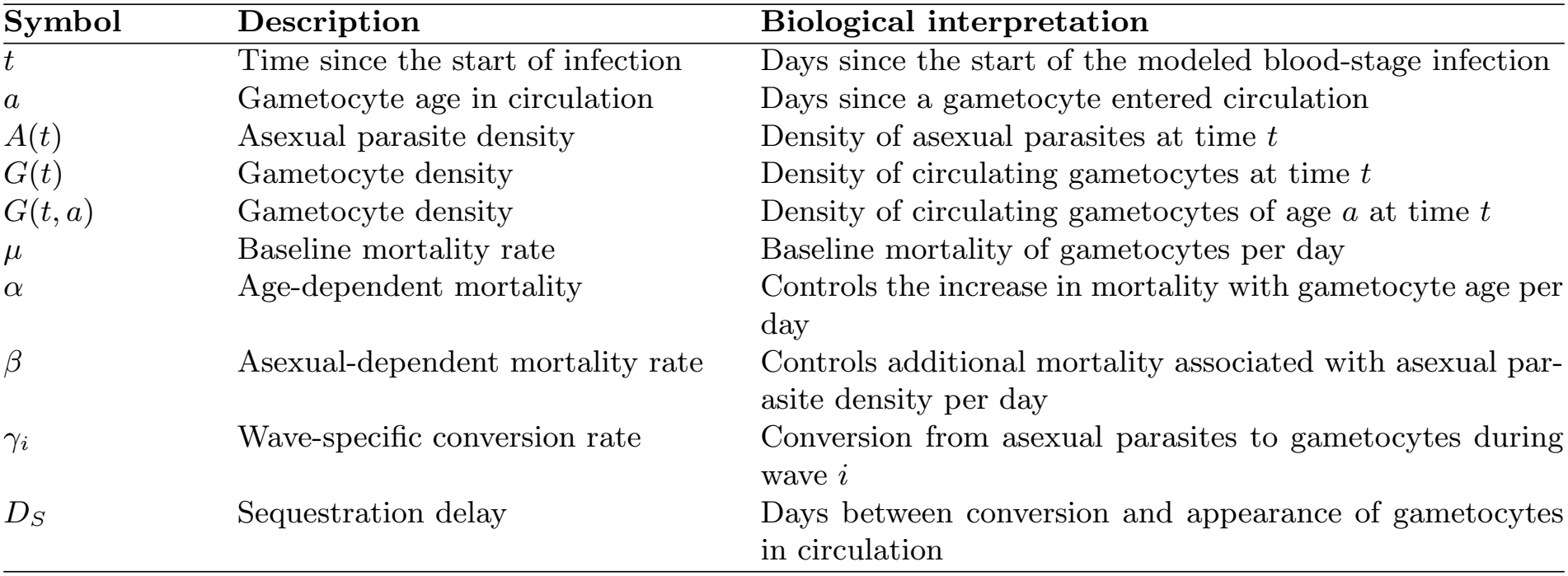
Model variables and parameters.

| **Symbol** | **Description** | **Biological interpretation** |
|---|---|---|
| *t* | Time since the start of infection | Days since the start of the modeled blood-stage infection |
| *a* | Gametocyte age in circulation | Days since a gametocyte entered circulation |
| *A*(*t*) | Asexual parasite density | Density of asexual parasites at time *t* |
| *G*(*t*) | Gametocyte density | Density of circulating gametocytes at time *t* |
| *G*(*t*, *a*) | Gametocyte density | Density of circulating gametocytes of age *a* at time *t* |
| *μ* | Baseline mortality rate | Baseline mortality of gametocytes per day |
| *α* | Age-dependent mortality | Controls the increase in mortality with gametocyte age per day |
| *β* | Asexual-dependent mortality rate | Controls additional mortality associated with asexual par-asite density per day |
| *γ*<sub>*i*</sub> | Wave-specific conversion rate | Conversion from asexual parasites to gametocytes during wave *i* |
| *D*<sub>*S*</sub> | Sequestration delay | Days between conversion and appearance of gametocytes in circulation |

Because daily asexual parasite observations are required as model input, missing asexual observations are linearly interpolated on their original scale. Following Diebner et al. [9] and Eichner et al. [10], asexual parasite waves are identified by locating peaks that exceed the six preceding and six following observations. The first wave begins at day zero and ends midway between the first two peaks, each subsequent wave extends between consecutive midpoints, and the final wave ends at the last observation. The conversion rate is assumed to be constant within each wave.

Using the method of characteristics, the PDE admits the solution

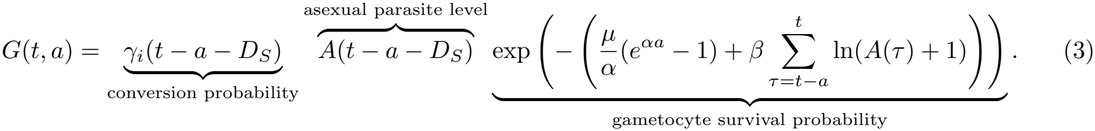

To improve numerical optimization, we estimate parameters that span several orders of magnitude on a base-10 logarithmic scale. Before evaluating Eq. (3), we transform the fitted values back to their original scales using 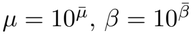, and 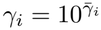.

### Adaptations of the base model

To investigate how model complexity affects practical identifiability, we consider a series of adaptations of the base model *M* (Eq (3)) in which selected mortality parameters are fixed either at zero or at previously estimated values. These adaptations allow us to assess whether reducing the number of parameters estimated simultaneously or removing components of the mortality function improves the accuracy of parameter estimation and practical identifiability.

The base model is evaluated using both profile likelihood analysis and Monte Carlo simulations, whereas the adaptations are evaluated using only Monte Carlo simulations (Section Monte Carlo analysis). This choice reflects the greater computational cost of profile likelihood analysis in our implementation. Monte Carlo simulations provide a less computationally demanding approach for comparing parameter recovery across model formulations under controlled levels of observational error. For these comparisons, we assume that the adaptations retain the structural identifiability of the base model; structural identifiability is not assessed separately for each adaptation.

Fixing selected mortality parameters at zero gives four alternative models, each with a different mortality formulation, in addition to the base model. These models are:

- **Age-dependent mortality (***M*_*β*_): Fixing *β* = 0 eliminates the contribution associated with asexual parasite density, leaving *µ*(*t, a*) = *µe*^*αa*^.
- **Mortality without age dependence (***M*_*α*_): Fixing *α* = 0 makes the term *µe*^*αa*^ independent of gametocyte age while retaining the contribution associated with asexual parasite density, giving *µ*(*t, a*) = *µ* + *β* ln(*A*(*t*) + 1).
- **Asexual-parasite-dependent mortality (***M*_*µ,α*_): Fixing *µ* = *α* = 0 eliminates the term *µe*^*αa*^, leaving only mortality associated with asexual parasite density, *µ*(*t, a*) = *β* ln(*A*(*t*) + 1). Once *µ* = 0, the mortality function no longer depends on *α*; we also set *α* = 0 to specify this model consistently.
- **Constant baseline mortality (***M*_*α,β*_): Fixing *α* = *β* = 0 gives constant gametocyte mortality, *µ*(*t, a*) = *µ*.

Note that the combination *β* = *µ* = 0 is not possible as setting *µ* = 0 removes the dependence on *α*.

In addition to the above formulations where various mortality parameters are set to zero, we also consider adaptations in which selected mortality parameters are fixed at the patient-specific estimates obtained from fitting the base model *M* to the original observations. Fixing selected mortality parameters at their patient-specific estimates reduces the number of parameters estimated simultaneously while retaining the corresponding mortality terms. This allows us to assess whether the wave-specific conversion rates can be recovered more accurately from noisy data when those mortality parameters are held fixed. These fixed parameters values are held constant across Monte Carlo replicates, while the remaining parameters are estimated for each synthetic data set. Thus, for each patient, the selected mortality parameters retain their values from the fit to the original observations, and the remaining free parameters, including the wave-specific conversion rates, are re-estimated separately for each Monte Carlo replicate by fitting the model to that replicate’s simulated data. Such adaptations are considered for both *M* and *M*_*β*_.

In the model notation, a parameter without a hat in the subscript is fixed at zero, whereas a parameter with a hat is fixed at its estimate from fitting the base model to the original observations. For example, *M*_*β*_ fixes 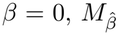 fixes 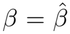, and 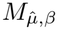 fixes both 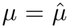 and *β* = 0. All wave-specific conversion rates (*γ*_*i*_) are estimated in every adaptation. Table 2 summarizes the fixed and estimated parameters for all model formulations.

**Table 2:**
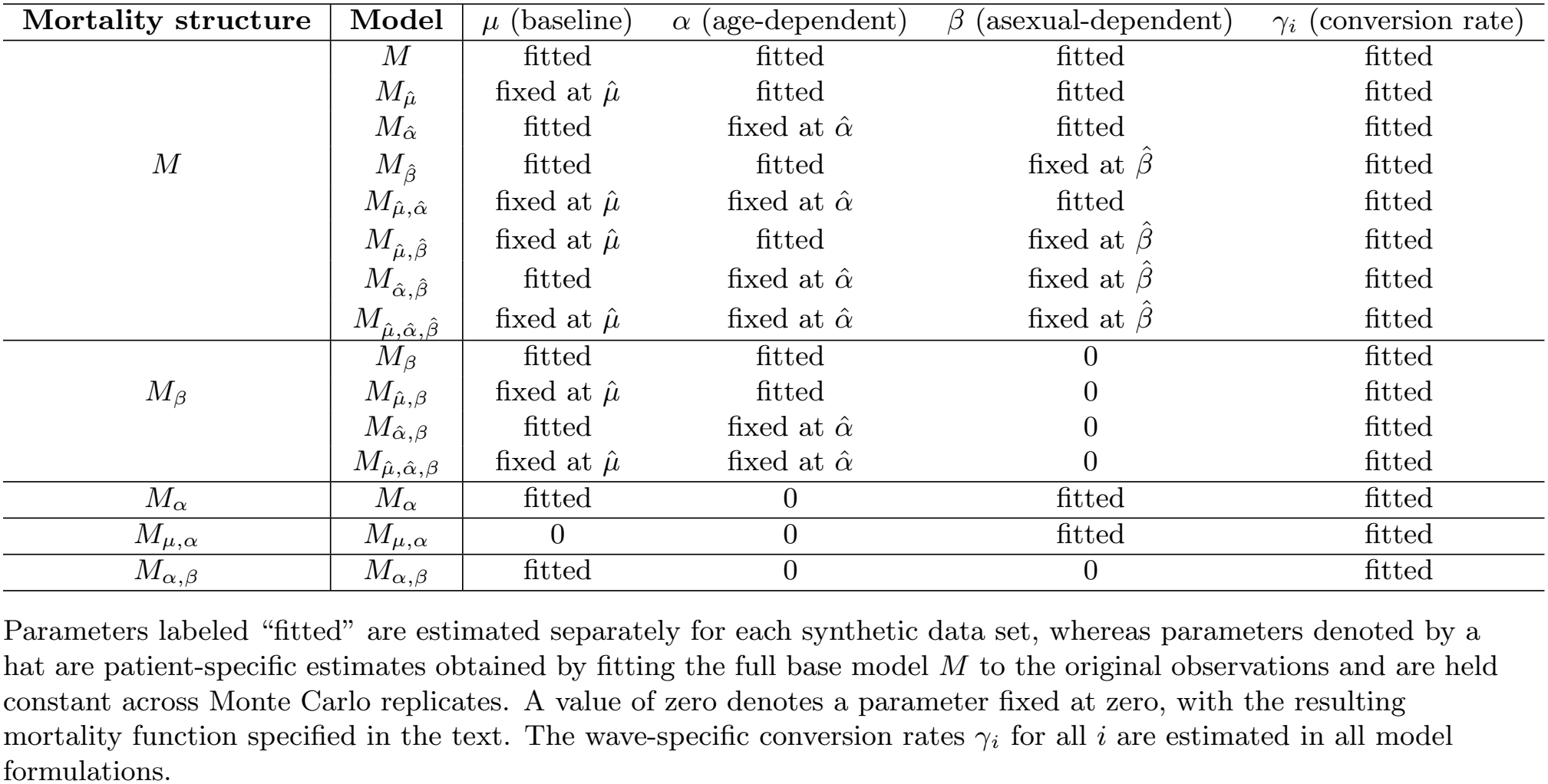
Fixed and estimated parameters in the model adaptations.

The model adaptations provide a systematic framework for evaluating how mortality structure and the number of estimated parameters affect the accuracy of parameter estimation with observational error.

### Malariatherapy data

Model fitting was performed using the malariatherapy dataset collected by the U.S. Public Health Service in Columbia, South Carolina and Milledgeville, Georgia [25] with the data courtesy of Drs. Williams and Jeffreys. The dataset consists of near-daily microscopy measurements of asexual parasite density and circulating gametocyte density obtained from patients infected with *Plasmodium falciparum*. Because gametocyte age is difficult to determine *in vivo*, the gametocyte measurements report the total density of circulating gametocytes across all ages, without a breakdown by age. Following Eichner et al. we rescale the reported gametocyte counts by one tenth, as they reported gametocytes to be ten times the observed counts [10].

We analyzed four representative anonymized patients (G54, S1050, G221, and S1204), which were also the focus of work by Eichner et al. [10]. These exhibit increasing levels of infection complexity as their infections contain one, two, seven, and eleven asexual parasite waves, respectively, resulting in an increasing number of conversion-rate parameters to estimate. The corresponding asexual and gametocyte data, and identified asexual parasite waves are shown in Fig 1.

**Figure 1:**
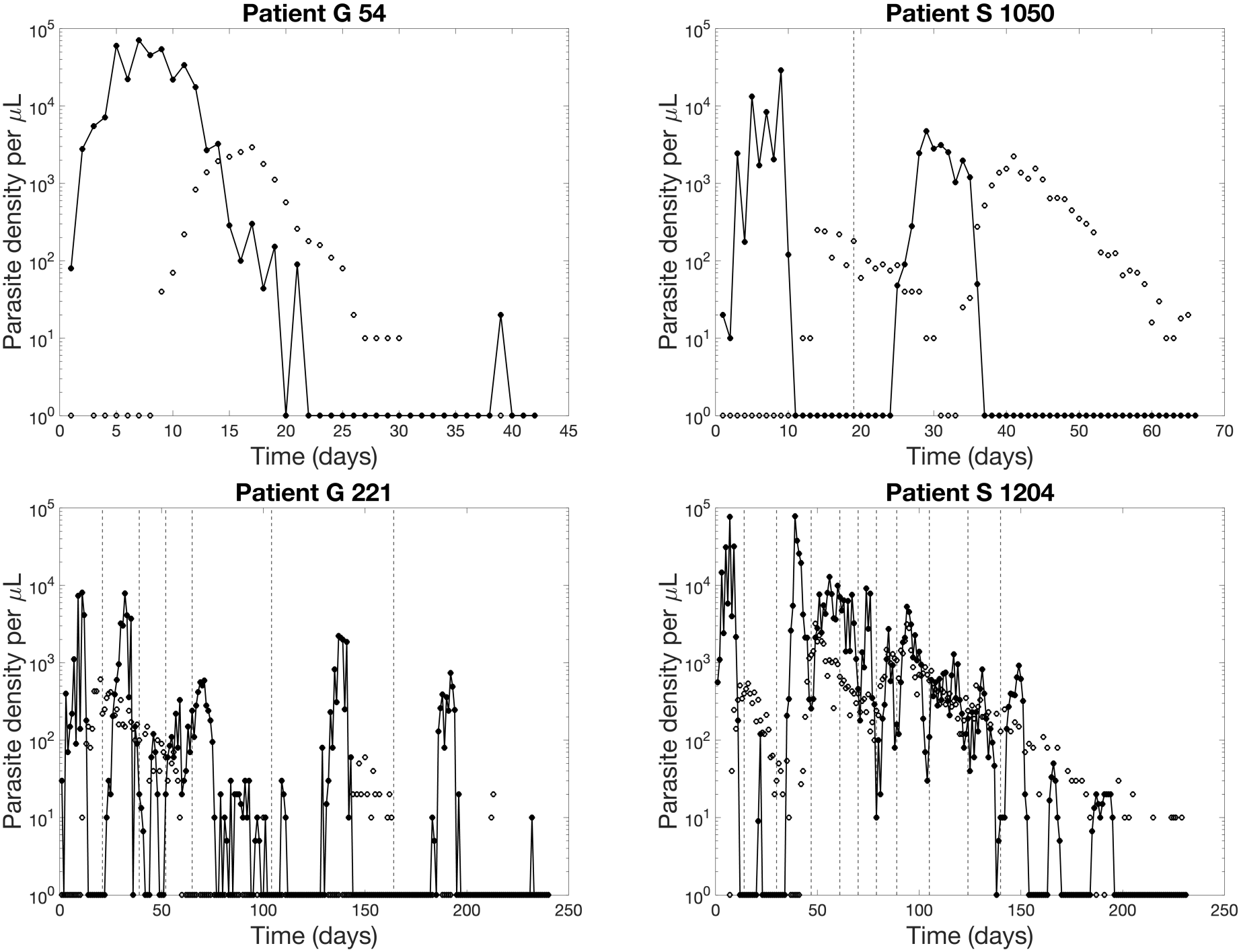
Asexual and gametocyte parasite density from four malariatherapy patients. Each graph represents the data of one of the four patients: G54 (top left), S1050 (top right), G221 (bottom left), S1204 (bottom right). The black dots connected by a thin line represent asexual data, the open circles are sexual (gametocyte) data, and the dashed lines represent breaks between subsequent asexual parasite waves.

### Parameter estimation

The parameters were estimated by maximum likelihood assuming that observed gametocyte counts follow independent Poisson distributions with means given by the model-predicted total gametocyte abundance, *G*(*t*),

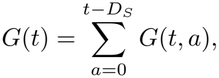

where *G*(*t, a*) denotes the density of gametocytes of age *a* at time *t* and *D*_*S*_ denotes the length of the sequestration period. The likelihood is

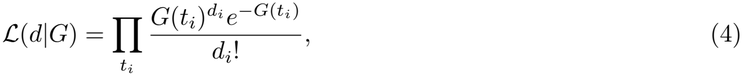

where *d*_*i*_ denotes the observed gametocyte count at time *t*_*i*_. Missing gametocyte observations were omitted from the likelihood calculation as described by Diebner et al. [9]. The resulting parameter set fit to the patient data via the Poisson likelihood is denoted by *θ*\*.

We estimated the parameters in MATLAB R2023b using `MultiStart` together with `fmincon` by minimizing the negative log-likelihood. We used `fmincon` to perform the minimization subject to parameter bounds using the default interior-point algorithm. We used ten `MultiStart` initializations to run `fmincon` from multiple starting points and selected the solution with the lowest negative log-likelihood. Initial parameter values were chosen to be biologically plausible but were not assumed to be close to the optimum. Bounds were imposed on log_10_(*µ*), log_10_(*β*), and log_10_(*γ*_*i*_) within [ −15, 0]. The lower bound was selected to permit extremely small parameter values while avoiding numerical difficulties associated with values that are effectively zero. The parameter *α* was constrained to [0, 1], following Eichner et al. [10].

### Identifiability analysis

#### Profile likelihood analysis

Structural and practical identifiability were assessed using the profile likelihood approach of Raue et al. [24]. Let *θ* = *{µ, α, β, γ*_*i*_*}* denote the parameter vector, and let *χ*^2^(*θ*) denote the negative log-likelihood for that parameter vector. For a parameter *θ*_*i*_ ∈ *θ*, the profile likelihood is defined as

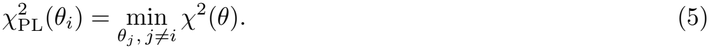

where *θ*_*i*_ is fixed while all remaining parameters are re-estimated by minimizing the negative log-likelihood. Repeating this procedure over a prescribed range of *θ*_*i*_ values yields the profile likelihood curve.

Confidence intervals were determined by comparing the profile likelihood to the minimum objective value, 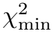. Parameter values satisfying

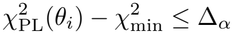

were included in the confidence interval, where Δ_*α*_ denotes the likelihood-ratio threshold corresponding to the desired confidence level, in this case 95%. The threshold Δ_*α*_ was determined using the simultaneous confidence threshold following the profile likelihood framework of Raue et al. [24]. For a 95% confidence level, Δ_*α*_ was taken as the 95th percentile of the *χ*^2^ distribution with degrees of freedom equal to the number of parameters re-estimated during profiling, i.e., |*θ* | −1, where |*θ*| denotes the total number of parameters in the model.

Identifiability was then characterized based on the profile likelihood [24]. A parameter is *non-structurally identifiable* when the profile likelihood remained essentially flat over the explored parameter range, indicating that multiple parameter combinations produced equivalent model fits. A parameter is *non-practically identifiable* when the profile likelihood exhibited a well-defined minimum but failed to cross the confidence threshold in one or both directions, resulting in an unbounded confidence interval. Finally, a parameter is *identifiable* when the profile likelihood exhibited a unique minimum and crossed the confidence threshold on both sides, resulting in a bounded confidence interval.

### Monte Carlo analysis

Practical identifiability was further assessed using a Monte Carlo simulation approach following Tuncer and Le [23]. For each patient and model formulation, the set of fitted parameters *θ*\* was used to generate the base model output, *G*(*t*_*i*_; *θ*\*) at each time point *t*_*i*_. Synthetic datasets were then generated by introducing multiplicative Gaussian error,

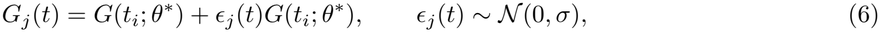

where *σ* represents the observational error level and *j* indexes the simulated dataset. For each error level, *N* = 100 synthetic datasets were generated.

Parameters were re-estimated for each synthetic dataset by minimizing the mean squared error between the simulated data and model output,

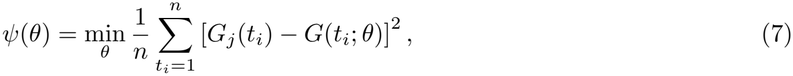

where *G*_*j*_(*t*_*i*_) is the simulated data set *j* at each time point *t*_*i*_. Optimization was performed in MATLAB using `fmincon`, with the parameter bounds described in Section Parameter estimation and initial parameter values given by the originally fitted parameter set *θ*\*.

Parameter identifiability was classified using the average relative error (ARE). For each model formulation, let *p* denote the number of estimated parameters and let *k* = 1, …, *p* index these parameters. For parameter *θ*^(*k*)^, the ARE at observational error level *σ* was calculated as

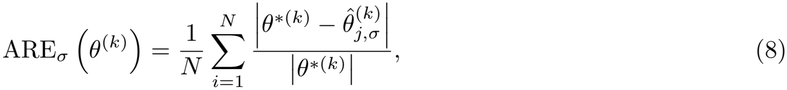

where *θ*^∗(*k*)^ is the reference value used to generate the synthetic data and 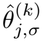 is its estimate from the *j*th synthetic data set at error level *σ*. Parameters held fixed are excluded from the ARE assessment. The procedure was repeated for observational error levels *σ* = 0, 0.01, 0.05, 0.1, 0.2, and 0.3.

Following [23], a parameter is considered *practically identifiable* if its ARE did not exceed the corresponding observational error level across the evaluated values of *σ*, i.e., ARE (*θ*^(*k*)^) ≤ *σ*. Otherwise, the parameter is classified as *practically non-identifiable* under this criterion if ARE_*σ*_(*θ*^(*k*)^) *> σ* for at least one evaluated error level. A model formulation was classified as practically identifiable only if the inequality held for every estimated parameter at every evaluated error level.

### Infectiousness under parameter variability

To investigate how variability in parameter estimates affects prediction of transmission potential, we calculated the cumulative infectiousness using the parameter sets obtained from the Monte Carlo simulation analysis. Here, daily host infectiousness is defined as the probability that a mosquito becomes infected after feeding on the host and cumulative host infectiousness sums across the infection. Following Huijben et al. [26], we related the predicted circulating gametocyte density *G*(*t*) to the daily probability using the density-infectivity equation

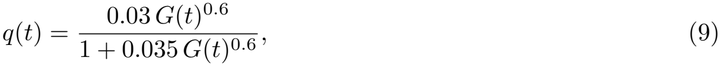

where *q*(*t*) is the predicted mosquito infection probability at time *t*.

For each parameter set estimated from a synthetic data set, we calculated the corresponding circulating gametocyte trajectory and daily mosquito infection probabilities. We then calculated cumulative infectiousness by summing these probabilities over each of the *n* time points given by

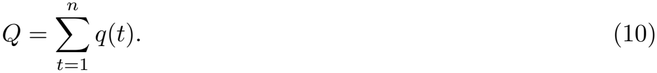

The resulting cumulative infectiousness trajectories were compared across Monte Carlo replicates and observational error levels to assess how variability in parameter estimates affects variability in predictions of transmission potential.

## Results

### Model fitting

The base model was fitted independently to the longitudinal malariatherapy data from each of the four patients using the maximum likelihood procedure described in Section Parameter estimation. The resulting best-fit trajectories are shown in Fig 2, together with the observed gametocyte counts. Overall, the fitted model captured the principal features of the observed gametocyte dynamics for each patient. The timing of the dominant gametocyte peaks and the overall temporal trends were reproduced well, although some discrepancies between the fitted trajectories and individual observations remained. These discrepancies are expected given the variability inherent in the experimental measurements and the mortality formulation assumed by the model.

**Figure 2:**
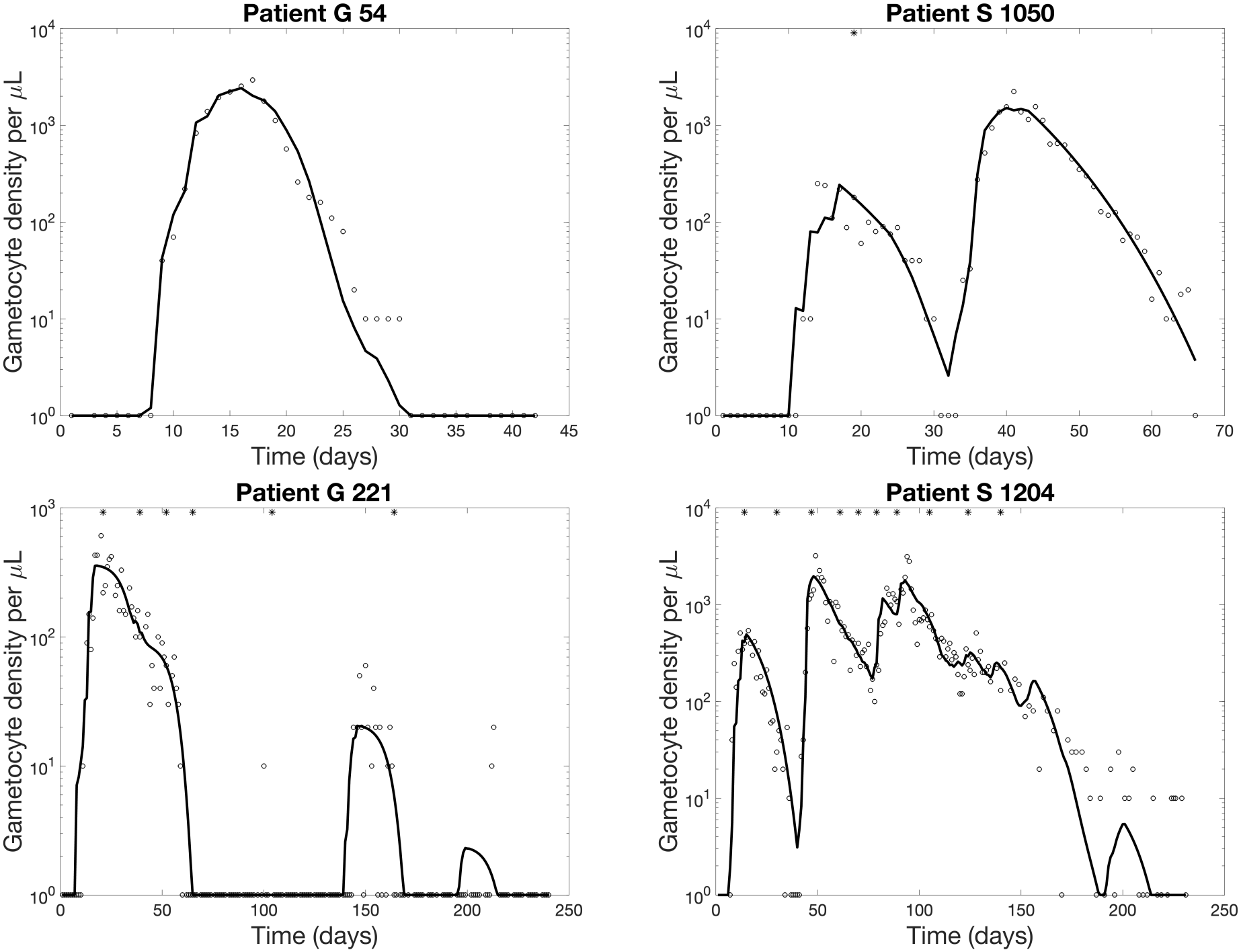
Gametocyte density observed and model fitted. Each panel shows the gametocyte density of one of our four patients: G54 (top left), S1050 (top right), G221 (bottom left), S1204 (bottom right). The open circles are gametocyte data, solid lines represent simulated gametocyte trajectories, and asterisks near the top of each panel mark the boundaries between asexual parasite waves.

The estimated parameter values are reported in Table 3. As the number of asexual parasite waves increased, so did the number of conversion-rate parameters requiring estimation. Specifically, patients G54, S1050, G221, and S1204 required estimation of one, two, seven, and eleven conversion-rate parameters, respectively. Consequently, the dimension of the optimization problem increased substantially across patients despite using the same underlying mathematical model. Although satisfactory fits were obtained for all four patients, the quality of the model fit alone does not indicate whether the estimated parameters are uniquely determined by the available data. We therefore next investigated parameter identifiability using profile likelihood analysis.

**Table 3:**
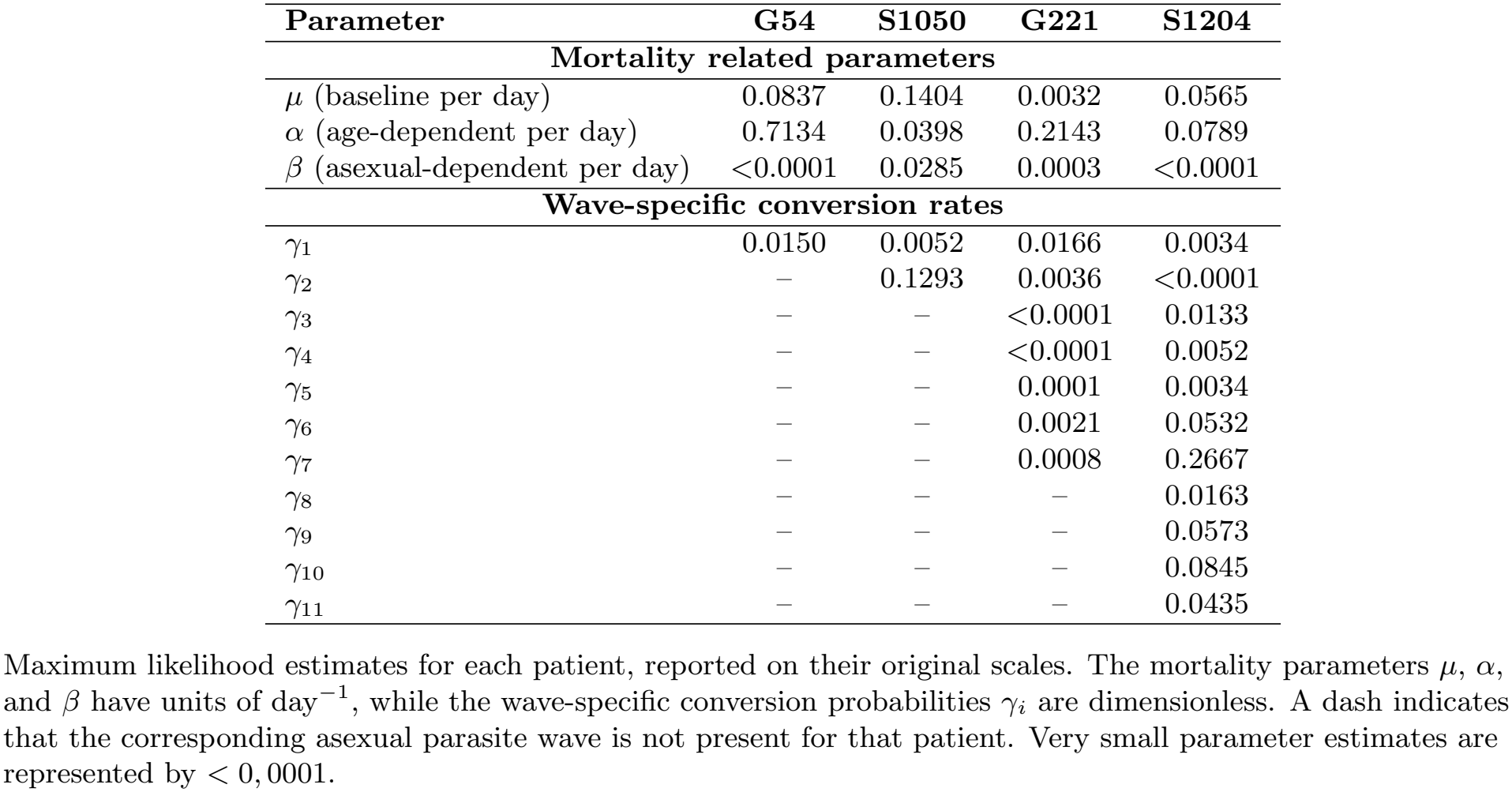
Parameter estimates (*θ*\*) obtained by maximizing the Poisson likelihood.

| **Parameter** | **G54** | **S1050** | **G221** | **S1204** |
|---|---|---|---|---|
| **Mortality related parameters** |  |  |  |  |
| *μ* (baseline per day) | 0.0837 | 0.1404 | 0.0032 | 0.0565 |
| *α* (age-dependent per day) | 0.7134 | 0.0398 | 0.2143 | 0.0789 |
| *β* (asexual-dependent per day) | <0.0001 | 0.0285 | 0.0003 | <0.0001 |
| **Wave-specific conversion rates** |  |  |  |  |
| *γ*<sub>1</sub> | 0.0150 | 0.0052 | 0.0166 | 0.0034 |
| *γ*<sub>2</sub> | – | 0.1293 | 0.0036 | <0.0001 |
| *γ*<sub>3</sub> | – | – | <0.0001 | 0.0133 |
| *γ*<sub>4</sub> | – | – | <0.0001 | 0.0052 |
| *γ*<sub>5</sub> | – | – | 0.0001 | 0.0034 |
| *γ*<sub>6</sub> | – | – | 0.0021 | 0.0532 |
| *γ*<sub>7</sub> | – | – | 0.0008 | 0.2667 |
| *γ*<sub>8</sub> | – | – | – | 0.0163 |
| *γ*<sub>9</sub> | – | – | – | 0.0573 |
| *γ*<sub>10</sub> | – | – | – | 0.0845 |
| *γ*<sub>11</sub> | – | – | – | 0.0435 |

Maximum likelihood estimates for each patient, reported on their original scales. The mortality parameters *μ*, *α*, and *β* have units of day<sup>−1</sup>, while the wave-specific conversion probabilities *γ*<sub>*i*</sub> are dimensionless. A dash indicates that the corresponding asexual parasite wave is not present for that patient. Very small parameter estimates are represented by < 0, 0001.

### Identifiability from profile likelihood

Profile likelihood analysis [24] revealed that the base model is not practically identifiable, but structurally identifiable, despite the satisfactory model fits to the gametocyte data shown in Fig 2. Profile likelihoods were computed for each of the parameters of the base model (mortality parameters *µ, α*, and *β*; and each wave-specific conversion rates, *γ*_*i*_) for all four patients. Parameters were classified according to three characteristic profile likelihood behaviors, illustrated schematically in Fig 3 (A-C). A profile that crossed the 95% confidence threshold on both sides of a well-defined minimum was classified as practical identifiable (Fig 3A), whereas a profile with a defined minimum that failed to cross the threshold in at least one direction was classified as non-practical identifiable (Fig 3B). Profiles that remained flat (not a clear minimum) over the explored parameter range were classified as non-identifiable (Fig 3C); however, this behavior was not observed for any of the parameters analyzed in the four patients. Representative profiles obtained from the patient data are shown in Fig 3 (D-E). For example, the profile for *µ* in patient G221 crossed the confidence threshold on both sides of its minimum (Fig 3D), providing a bounded confidence interval and indicating practical identifiability. In contrast, the profile likelihood for *β* in patient G54 exhibited a clear minimum but crossed the confidence threshold only in the upper direction (Fig 3E), indicating practical non-identifiability.

**Figure 3:**
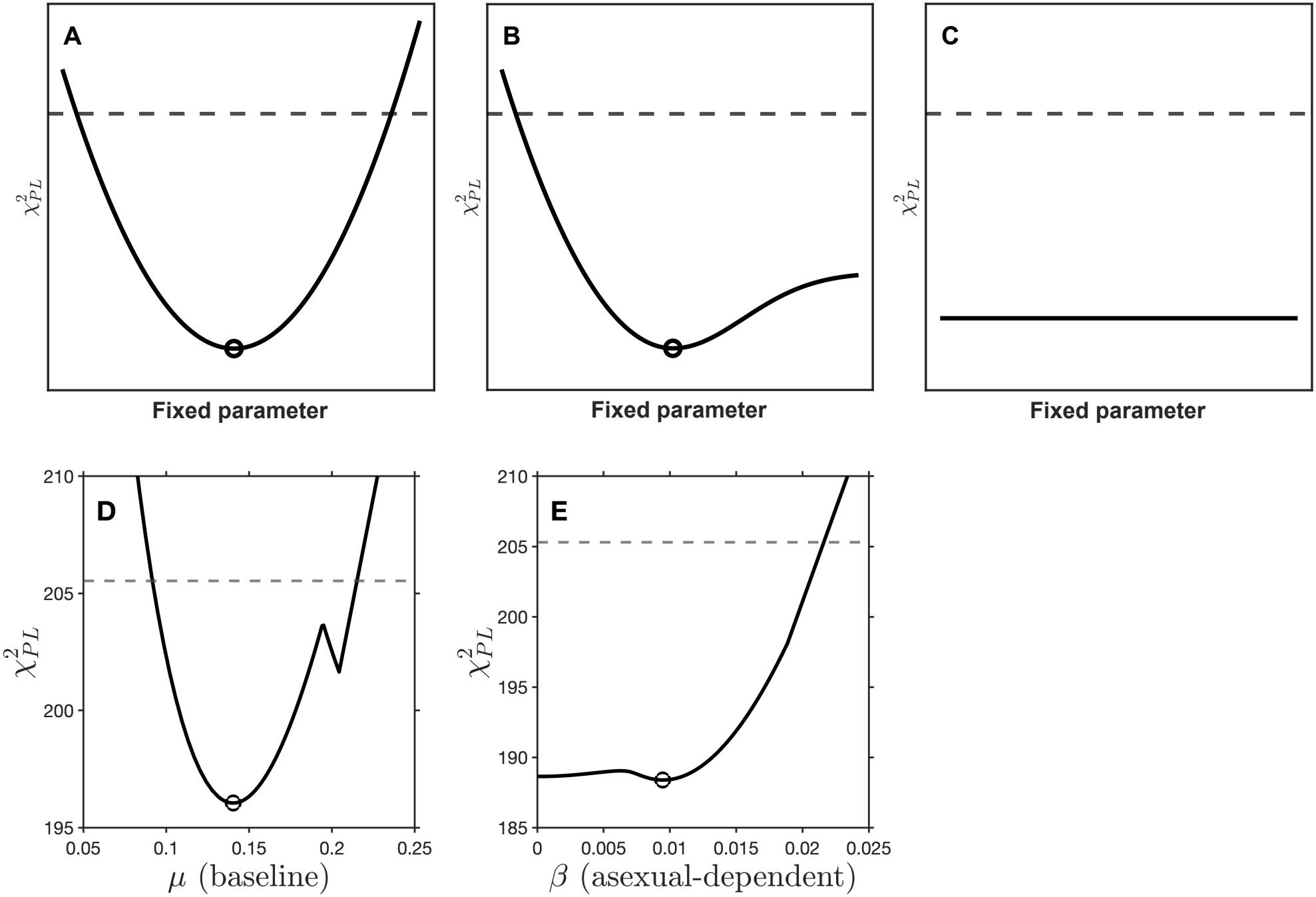
Profile likelihood behaviors and examples from patient data. Representations of the profile likelihood behaviors used to classify parameter identifiability: (A) practically identifiable parameter, (B) practically non-identifiable parameter, (C) a non-identifiable parameter. Example profile likelihoods from the data fitting: (D) *µ* in patient S1050, illustrating identifiability and (E) *β* in patient G221, illustrating practical non-identifiability. The dashed line indicates the 95% confidence threshold, and the circular marker denotes the estimated parameter value corresponding to the minimum profile likelihood.

Across the four patients, the same identifiability was observed for a given mortality parameter: *µ* was practical identifiable for all four patients, whereas *α* and *β* were non-practical identifiable for all four patients. The identifiability of the wave-specific conversion rates *γ*_*i*_ varied both within and across patients, with some conversion rates being identifiable and others non-practical identifiable. The complete identifiability classification for each patient and parameter is summarized in Table 4.

**Table 4:** Profile likelihood identifiability classification.

| **Parameter** | **G54** | **S1050** | **G221** | **S1204** |
|---|---|---|---|---|
| *μ* (baseline) | Identifiable | Identifiable | Identifiable | Identifiable |
| *α* (age-dependent) | Non-practical | Non-practical | Non-practical | Non-practical |
| *β* (asexual-dependent) | Non-practical | Non-practical | Non-practical | Non-practical |
| **Wave-specific conversion rates** |  |  |  |  |
| *γ*<sub>1</sub> | Identifiable | Identifiable | Identifiable | Identifiable |
| *γ*<sub>2</sub> | – | Identifiable | Non-practical | Non-practical |
| *γ*<sub>3</sub> | – | – | Non-practical | Identifiable |
| *γ*<sub>4</sub> | – | – | Non-practical | Non-practical |
| *γ*<sub>5</sub> | – | – | Non-practical | Non-practical |
| *γ*<sub>6</sub> | – | – | Identifiable | Identifiable |
| *γ*<sub>7</sub> | – | – | Identifiable | Identifiable |
| *γ*<sub>8</sub> | – | – | – | Non-practical |
| *γ*<sub>9</sub> | – | – | – | Identifiable |
| *γ*<sub>10</sub> | – | – | – | Identifiable |
| *γ*<sub>11</sub> | – | – | – | Identifiable |

Identifiability classification of the mortality parameters (*μ*, *α*, and *β*) and wave-specific conversion rates (*γ<sub>i</sub>*) for each patient based on profile likelihood analysis. Parameters are classified as identifiable when the profile likelihood crosses the 95% confidence threshold on both sides of the minimum, and as non-practical identifiable when a bounded confidence interval is not obtained over the explored parameter range. A dash indicates the corresponding asexual parasite wave is not present for that patient.

All wave-specific conversion rates were identifiable for G54 and S1050, whereas G221 and S1204 exhibited both identifiable and non-practical identifiable conversion rates. For G221, *γ*_1_, *γ*_6_, and *γ*_7_ were identifiable, whereas *γ*_2_, *γ*_3_, *γ*_4_, and *γ*_5_ are non-practical identifiable since they did not yield bounded confidence intervals. These non-identifiable parameters nevertheless exhibited different profile shapes. The profile for *γ*_2_ had a well-defined interior minimum and crossed the confidence threshold toward larger values but remained below it toward smaller values. In contrast, the estimates of *γ*_3_ and *γ*_4_ were near the lower parameter bound, with profiles increasing toward larger values without providing lower confidence bounds. The profile for *γ*_5_ also had an interior minimum but did not yield a bounded confidence interval over the explored range. For G221, these differences in profile shape may reflect variation in how strongly individual asexual parasite waves contribute to the observed gametocyte dynamics, together with compensation by other conversion and mortality parameters during reoptimization. The near-boundary minima for *γ*_3_ and *γ*_4_ suggest that near to zero or no conversion during these waves is compatible with the data, whereas the interior minima for *γ*_2_ and *γ*_5_ favor positive conversion estimates without constraining them on both sides at the specified confidence level. For S1204, *γ*_1_, *γ*_3_, *γ*_6_, *γ*_7_, *γ*_9_, *γ*_10_, and *γ*_11_ were identifiable, whereas *γ*_2_, *γ*_4_, *γ*_5_, and *γ*_8_ were non-practical identifiable. The complete profile likelihood plots for all four patients are provided in the Supplementary Material (S1 Fig–S4 Fig).

The parameter estimates further revealed that non-practical identifiability was not restricted to conversion rates with values close to zero. In G221, the estimates of *γ*_3_ and *γ*_4_ were both less than 0.0001, as was the estimate of *γ*_2_ in S1204. However, other non-practical identifiable conversion rates were estimated farther from zero, including *γ*_2_ = 0.0036 in G221 and *γ*_4_ = 0.0052, *γ*_5_ = 0.0034, and *γ*_8_ = 0.0163 in S1204. Moreover, several conversion rates with estimates of comparable magnitude were practical identifiable. Therefore, while estimates near zero were associated with poorly constrained profiles in some cases, fitted conversion rate values alone did not determine practical identifiability.

Overall, these results demonstrate that satisfactory agreement between the fitted model trajectories and the observed gametocyte data does not necessarily imply that all model parameters can be estimated with sufficient precision. Among the mortality parameters, *µ*, which represents the baseline mortality rate of gametocytes, was practically identifiable for all four patients, indicating that its estimated values are well constrained by the available patient data. In contrast, the parameters associated with age-dependent (*α*) and asexual-parasite-dependent (*β*) mortality were consistently non-practical identifiable. Thus, among the mortality mechanisms considered in the model, the data provide the strongest support for the estimated baseline mortality rate. Importantly, the wave-specific conversion rates, *γ*_*i*_, which quantify the conversion of asexual parasites into the transmissible gametocyte stage and are a primary focus of this study, included both practically identifiable and practically non-identifiable parameters. Several conversion rates were practical identifiable and, therefore could be estimated with confidence from the available data, whereas others did not yield bounded confidence intervals over the parameter ranges explored. These results indicate that the ability to reliably infer sexual conversion is wave-specific, even within the same patient, emphasizing the importance of assessing parameter identifiability before interpreting estimated conversion rates biologically.

### Parameter relationships underlying non-identifiability

To identify compensatory relationships relevant to non-practical identifiability, we plot parameter combinations that give similar fits to the data, focusing on trajectories for which the profile likelihood remained below the confidence threshold as changes in the fixed parameter were accompanied by changes in the re-estimated parameters. These trajectories indicate parameter combinations that can vary while maintaining similar fits to the data. The appearance of patterns between parameters indicates compensatory relationships.

A consistent compensatory relationship was observed between natural mortality, *µ*, and age-dependent mortality, *α*. Across patients, increasing *α* was accompanied by a decrease in the re-estimated value of *µ*, as illustrated for G54 and S1050 in Fig 4 (top row). Thus, different combinations of natural and age-dependent mortality produced similar fits to the observed data. Within the region where the profile likelihood remained below the confidence threshold, this negative relationship suggests that compensation between natural and age-dependent mortality may contribute to the non-practical identifiability of *α*. When *α* was profiled, the profile likelihood remained below the confidence threshold as it approached the upper bound of its domain. In contrast, when *µ* was profiled, re-estimation of the remaining parameters was not sufficient to compensate for changes in *µ*, and the profile likelihood crossed the confidence threshold within the domain on both sides of the optimal *µ* value. Thus, although *α* and *µ* exhibit a compensatory relationship, their profile likelihoods differ in their boundedness, with *α* non-practically identifiable and *µ* practically identifiable across patients.

**Figure 4:**
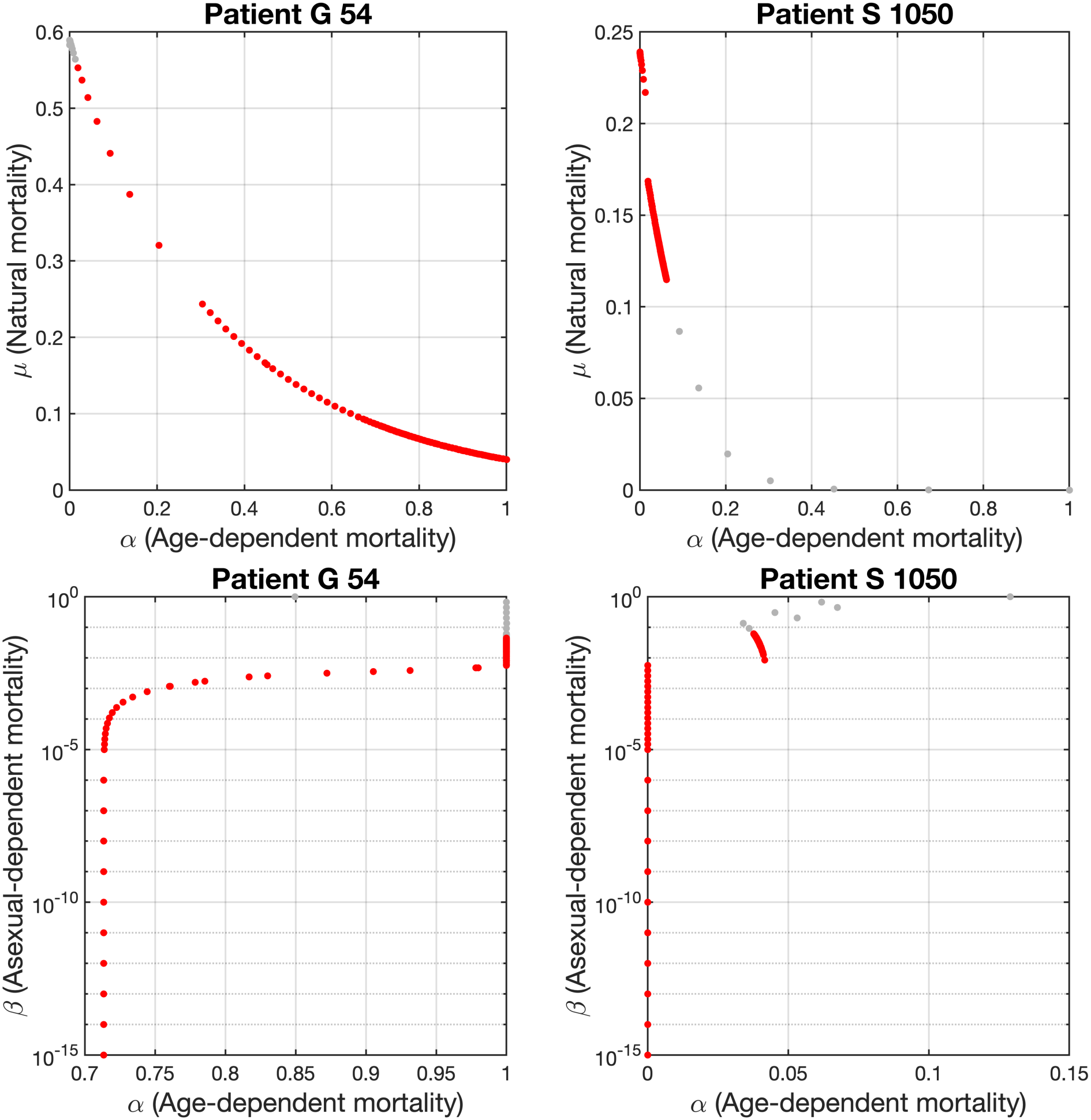
Compensatory relationships among mortality parameters arising in profile likelihood analysis. Selected parameter relationships for S1050 (right) and G54 (left). The top row shows the re-estimated natural mortality parameter *µ* as *α* is fixed along its profile likelihood. The bottom row shows the re-estimated age-dependent mortality parameter *α* as *β* is fixed along its profile likelihood. At each profile point, all parameters other than the profiled parameter were re-estimated. Red points indicate parameter combinations with profile likelihood values below the confidence threshold, while gray points indicate values above the threshold.

The relationships involving time-dependent mortality *β* and other parameters differed substantially among patients, consistent with the differences in its parameter estimates (Table 3). For G54, the estimated value of *β* was extremely small: 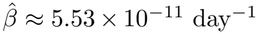. Accordingly, solutions below the confidence threshold were found in a region where *β* remained near 10^−10^ while the other mortality parameters varied. When *β* itself was profiled, solutions below the confidence threshold were accompanied by changes in the re-estimated *α*, with *α* generally increasing as *β* increased (Fig 4, bottom left). This trajectory demonstrates that changes in time-dependent mortality can be accommodated by adjustments in age-dependent mortality.

In contrast, S1050 had a substantially larger estimate of 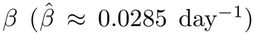, while G221 had an intermediate estimate 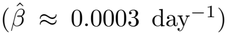. S1204, similar to G54, had a much smaller estimate 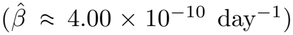. Despite these differences, *β* was non-practically identifiable for all patients. Thus, practical non-identifiability of *β* was not restricted to cases in which its parameter estimation was close to zero. For example, the relationship between *β* and the re-estimated *α* for S1050 (Fig 4, bottom right) differs from that observed for G54, despite *β* being non-practically identifiable in both patients. These differences indicate that changes in *β* can be compensated by changes in the other mortality parameters in a patient-specific manner while maintaining similar fits.

Together, these results suggest that the uncertainty in *β* does not arise from a single pairwise relationships that is conserved across patients. Rather, the model fitting attributes the contribution of mortality among the natural, age-dependent, and time-dependent components in a patient-specific manner. Consequently, substantially different *β* values (across orders of magnitude on a log scale) are estimated for the same observed parasitemia, limiting the ability to independently determine the magnitude of the time-dependent mortality component.

### Practical identifiability using Monte Carlo simulations

The Monte Carlo analysis revealed substantial differences in practical identifiability across patients and model formulations (Table 5). For the base model *M*, no patient satisfied the practical identifiability criterion for all estimated parameters, and thus none were considered practically identifiable. The mortality parameters *α* and 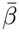 failed the ARE criterion for all four patients, while *µ* also failed the criterion for G54, G221, and S1204. All wave-specific conversion rates were identifiable for patients G54 and S1050, which have shorter infections with fewer asexual waves. In contrast, for patients with longer infections and more asexual waves, some conversion rates were never identifiable including 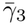 and 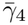 for G221 and 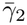 for S1204.

**Table 5:**
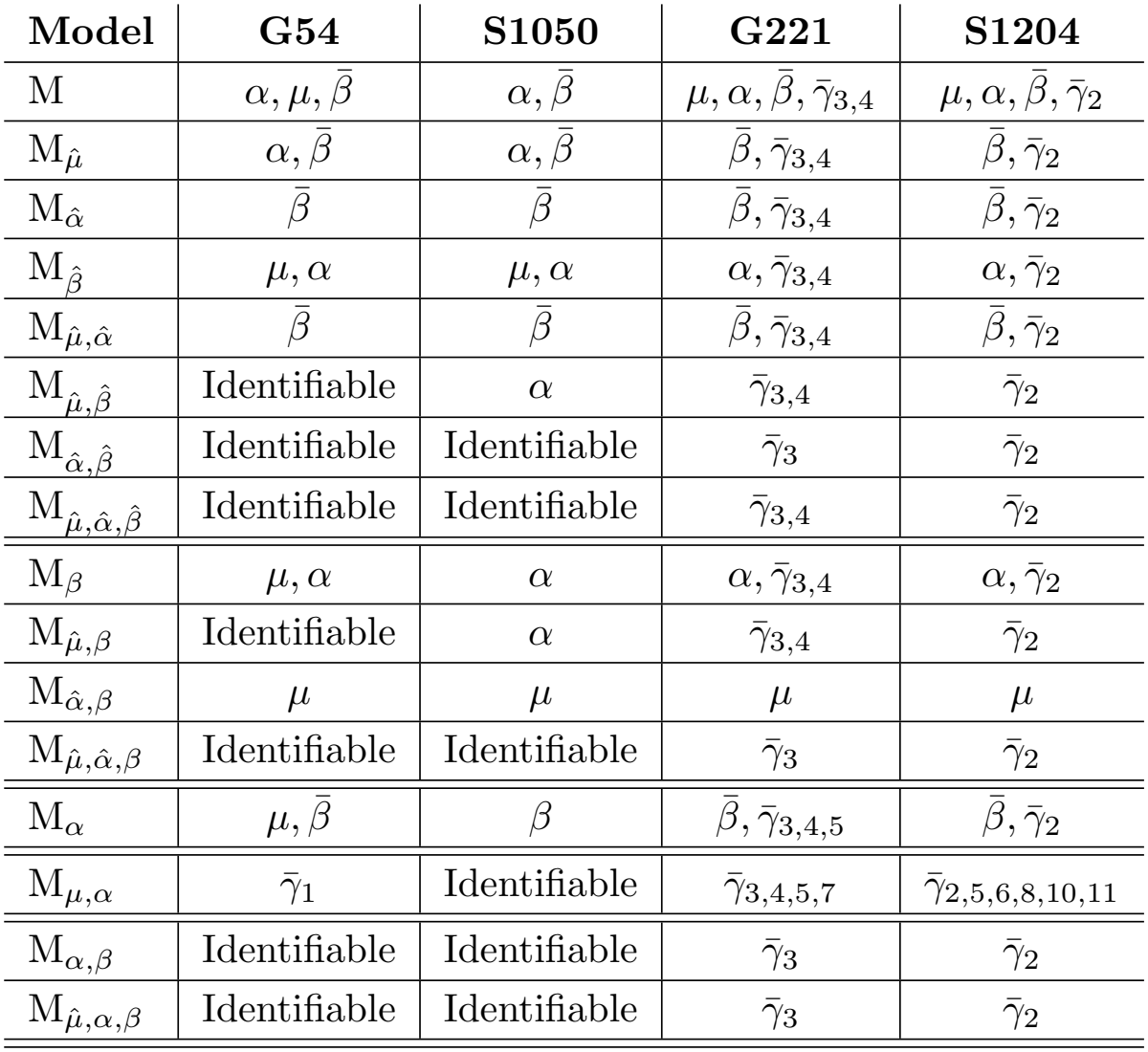
Practical identifiability assessed by Monte Carlo simulation. Parameters that did not satisfy the practical identifiability criterion, ARE(*θ*^(*k*)^) ≤ *σ*, across the evaluated observational error levels are reported for each model formulation and patient. “Identifiable” indicates that all parameters estimated under the corresponding formulation satisfied the criterion described in the Methods (Section Monte Carlo analysis). Double horizontal lines separate groups of model formulations with the same mortality structure and the same parameter values used to generate synthetic data; formulations within each group differ in which parameters are estimated or held fixed.

Fixing mortality related parameters at their fitted values generally improved practical identifiability, although the effect depended on which parameters were fixed. For G54, fixing both *µ* and 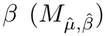 or both *α* and 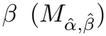 resulted in practical identifiability of all remaining parameters. Fixing all three mortality parameters 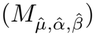 was also identifiable. For S1050, fixing *α* and 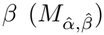 was sufficient for all remaining parameters to be practically identifiable. Similarly, fixing *µ, α*, and 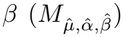 resulted in practical identifiability of all remaining parameters. In contrast, for G221 and S1204, no combination of fixed mortality-related parameters considered in this analysis resulted in all remaining parameters being identifiable. The parameters that continued to be non-identifiable were primarily wave-specific conversion rates, particularly 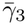 and 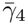 for G221 and 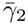 for S1204.

Figure 5 compares fitted wave-specific conversion probabilities across mortality formulations. Estimates varied across formulations, with particularly pronounced differences for some waves under the asexual-dependent mortality model *M*_*µ,α*_. For G221, the estimated conversion probabilities 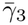 and 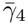 were below 10^−4^ across all five formulations shown, as was the estimate for 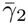 of patient S1204. However, small estimates were not invariably associated with practical non-identifiability. For example, 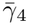 for G221 satisfied the ARE criterion under the constant-mortality model *M*_*α,β*_ despite its small fitted value. Conversely, several larger conversion probabilities failed the criterion under *M*_*µ,α*_, including those for 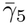 and 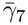 of G221 and 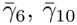, and 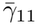 of S1204. Thus, practical identifiability was not determined solely by the magnitude of the fitted conversion probability.

**Figure 5:**
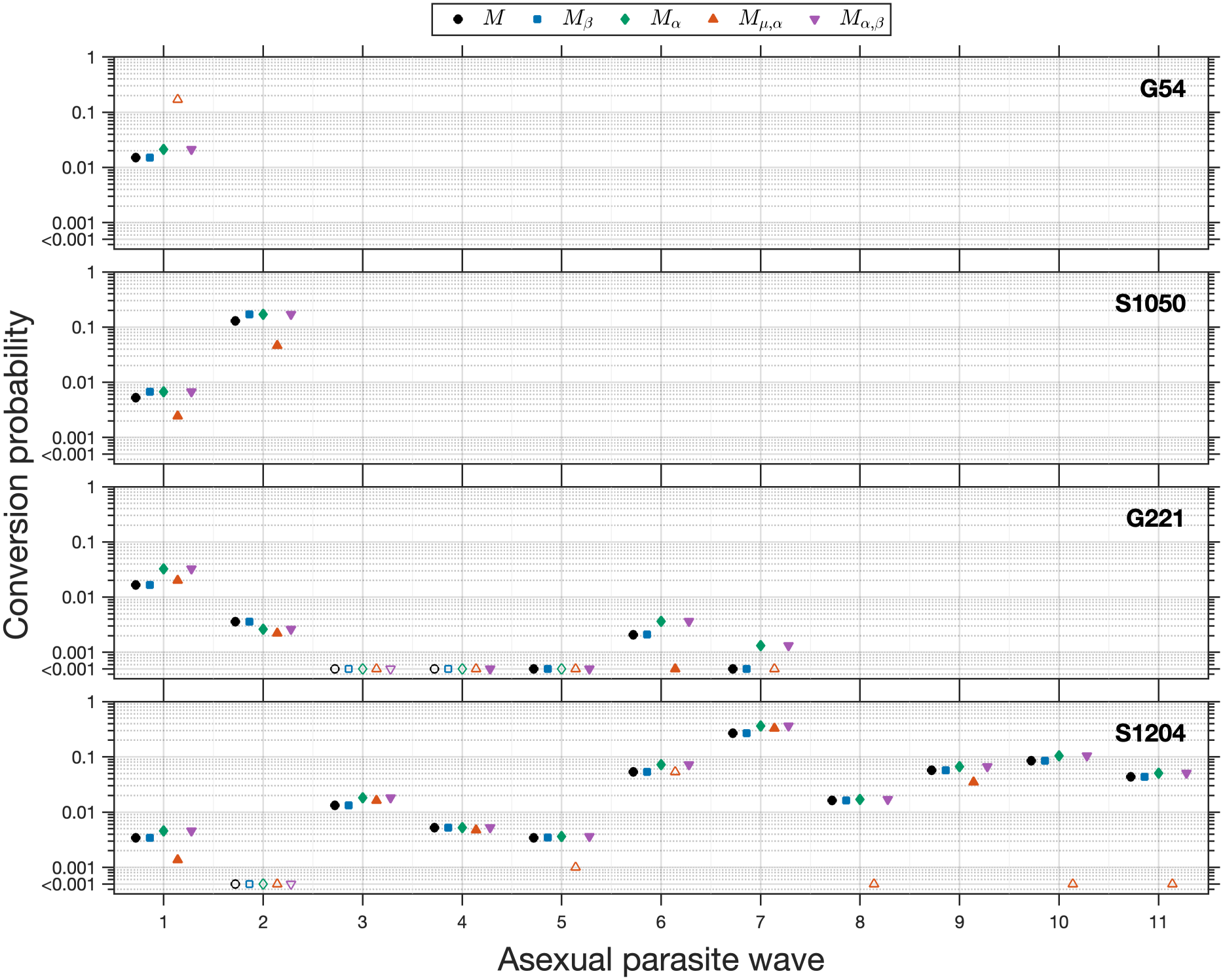
Fitted wave-specific conversion probabilities across mortality formulations. Panels show estimates for patients G54, S1050, G221, and S1204. Colors and symbols distinguish the base model *M* and the reduced mortality formulations *M*_*β*_, *M*_*µ,α*_, *M*_*α*_, and *M*_*α,β*_. Open symbols indicate non-practical identifiability of a parameter. Conversion probabilities are plotted by asexual parasite wave on a logarithmic vertical scale; estimates below 10^−4^ are displayed at the position labeled *<* 0.0001. Horizontal offsets separate estimates for the same wave across formulations.

The Monte Carlo and profile likelihood analyses showed agreement for some parameters but differed in their classification of others. In the base model, both approaches classified *α* and *β* as non-practically identifiable across all four patients. The classification of *µ*, however, differed between the two analyses. Profile likelihood classified *µ* as practically identifiable for all four patients, whereas in the Monte Carlo analysis, *µ* exceeded by a small difference the ARE criterion for G54, G221, and S1204 (S1 Table). Differences between the two analyses were also observed for individual wave-specific conversion rates.

### Consequences of parameter practical non-identifiability for infectiousness

While the Monte Carlo analysis showed that several individual parameters failed the practical identifiability ARE criterion under observational error (Table 5), we further examined whether variability in these parameter estimates translated into variability in predicted final cumulative infectiousness, a biologically relevant quantity, calculated as described in the Section Infectiousness under parameter variability.

Figure 6 shows the distributions of final cumulative infectiousness across Monte Carlo realizations for all four patients, normalized by their respective reference values calculated using the parameter sets used to generate the synthetic data (0% noise level). A normalized value of 1 therefore indicates agreement with the reference. At low observational error levels, the distributions were narrowly concentrated around 1. As observational error increased, the distributions generally became more dispersed and shifted toward values below 1, although the extent of these changes differed among patients. To give an indication of the level of potential transmission, cumulative infectiousness trajectories at 30% observational error are shown in S5 Fig and distributions of final cumulative infectiousness on the original scale, with patient-specific vertical-axis limits, are shown in S6 Fig. Longer infections result in higher cumulative infectiousness as expected.

**Figure 6:**
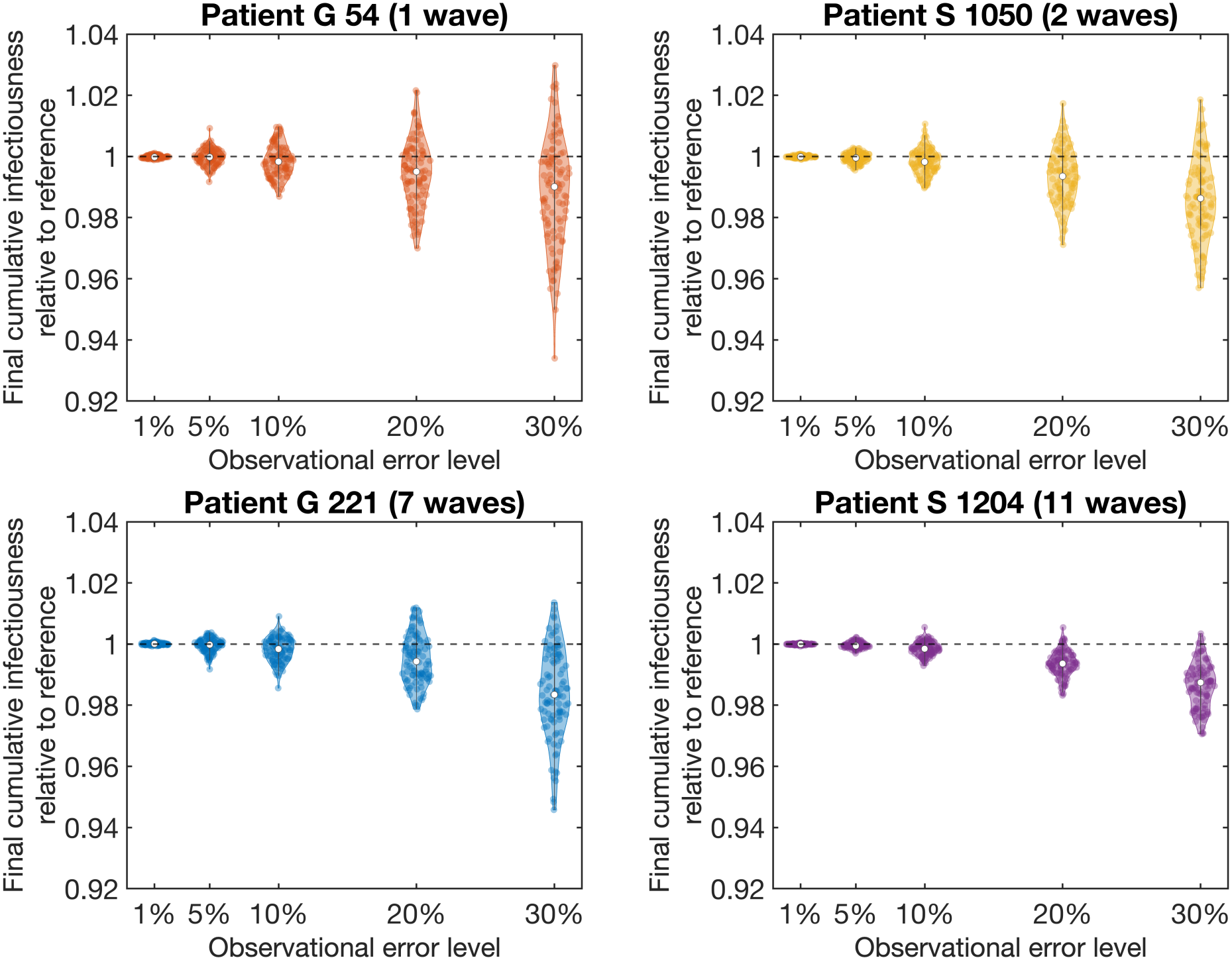
Normalized final cumulative infectiousness across observational error levels. Violin plots show the distributions of final cumulative infectiousness across Monte Carlo realizations, normalized by the patient-specific reference value obtained at 0% observational error. Violin widths indicate estimated density, colored points represent individual realizations, and white points indicate medians. Internal boxes show the interquartile range. The dashed horizontal line at 1 indicates agreement with the reference; values below or above 1 indicate lower or higher cumulative infectiousness, respectively. Final cumulative infectiousness on the original scale is found in Fig. S6 Fig.

Despite this increase in variability, final cumulative infectiousness remained relatively close to the patient-specific reference values across the evaluated error levels. This consistency was observed even for G221 and S1204, for which some wave-specific conversion rates remained practically non-identifiable, as well as for patients with practically non-identifiable mortality parameters.

These results distinguish practical parameter identifiability from the variability of model-derived predictions. Individual parameters could fail the ARE criterion while the corresponding predictions of final cumulative infectiousness remained comparatively stable. Thus, uncertainty in individual parameter estimates did not necessarily lead to similarly large variation in this measure of transmission potential under the model and observational error levels considered.

## Discussion

A central question in within-host malaria modeling is whether observed asexual parasite and circulating gametocyte densities can reliably distinguish gametocyte production from survival. Models developed by Diebner et al. and Eichner et al. provide a framework for estimating conversion probabilities and gametocyte survival from longitudinal observations [9, 10], but the reliability of individual estimates requires explicit assessment. Here, profile likelihood and Monte Carlo simulation identified limitations in estimating mortality and wave-specific conversion parameters from these models fitted to four malariatherapy patient records. The age-dependent and asexual-dependent mortality parameters were practically non-identifiable in the base model under both approaches, while conversion-rate identifiability differed among patients and waves. Simplifying mortality or fixing selected mortality parameters improved practical identifiability without resolving uncertainty in every conversion rate. Nevertheless, final cumulative infectiousness remained comparatively stable across Monte Carlo realizations, distinguishing uncertainty in individual parameters from variability in this model-derived output.

Compensatory relationships among mortality parameters provide one possible explanation for the uncertainty observed here. Because *µ, α*, and *β* jointly determine gametocyte survival, changes in one component can be accompanied by adjustments in the others while preserving similar fits. In particular, increasing *α* was accompanied by decreasing *µ* among parameter combinations below the confidence threshold (Fig 4). This relationship is compatible with the profile-likelihood classification of *α* as practically non-identifiable and *µ* as practically identifiable: the acceptable parameter combinations can extend across a broad range of *α* while remaining within a bounded range of *µ*. Thus, the observed compensation does not imply that the two parameters are equally constrained. In biological terms, the observed gametocyte densities can constrain baseline mortality while leaving substantial uncertainty about how strongly mortality changes with gametocyte age. More broadly, the biological insight sought from model fits can exceed what the type and resolution of the available measurements can support. For example, even when the model fits total circulating gametocyte densities well, those measurements may provide limited information to use fitted values of *β*. Thus making it challenging to accurately quantify the contribution of adaptive immunity to gametocyte mortality.

The profile likelihood and Monte Carlo analyses differed in their classification of some parameters, particularly *µ*. Profile likelihood classified *µ* as practically identifiable for all four patients, whereas its ARE exceeded the prescribed threshold for G54, G221, and S1204. These outcomes address different questions. Profile likelihood determines whether parameter values are constrained by the original observations at a specified confidence level, while the Monte Carlo criterion compares the average relative error in re-estimated parameters with the imposed observational error level [24, 27]. A bounded profile-likelihood interval therefore does not require the ARE to fall below this separate threshold. The magnitude of an ARE exceedance also matters: failing the chosen criterion by a small amount does not need to indicate the same degree of estimation uncertainty as a substantially larger exceedance. Tuncer et al. distinguish weak practical identifiability from practical non-identifiability using additional ARE thresholds [27]. Although we retain the binary criterion specified in our Methods, the numerical ARE values should therefore be considered alongside the reported classifications.

The model adaptations showed that mortality assumptions affected both practical identifiability and the fitted magnitudes of conversion probabilities (Table 5, Fig 5). For G54 and S1050, all conversion rates satisfied the Monte Carlo criterion when all mortality parameters were fixed at their fitted values, and the constant-mortality formulation yielded practical identifiability of all estimated parameters. However, Figure 5 shows that changing the mortality formulation could also change the inferred conversion probabilities, particularly under the asexual-dependent mortality model *M*_*µ,α*_. Because circulating gametocyte densities reflect both production and survival, these differences suggest that the inferred contribution of conversion depends on how mortality is represented. Improved parameter recovery under a simpler formulation therefore does not establish that omitted mortality mechanisms are biologically absent or that the resulting conversion estimates are closer to their biological values. Likewise, fixing mortality parameters evaluates conversion-rate estimation conditional on those values and does not propagate uncertainty in the fixed parameters.

Simplifying mortality did not resolve all conversion-rate uncertainty. In the constant-mortality model, 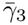 in G221 and 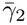 in S1204 still failed the ARE criterion. These estimates were below 10^−4^ across all five mortality formulations shown in Figure 5. Such small reference values make relative estimation errors sensitive to small absolute changes. Nevertheless, magnitude alone did not determine practical identifiability: the similarly small 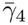 estimate for G221 satisfied the criterion under the constant-mortality model, whereas several larger estimates for S1204 failed under *M*_*µ,α*_ (Table 5). Another possible source of uncertainty is that circulating gametocyte observations combine contributions from different asexual waves and gametocyte ages, making individual wave contributions difficult to distinguish. These mechanisms may contribute to the persistent uncertainty, although their individual contributions were not quantified here. The greater number of uncertain conversion parameters in the longer infections also suggests a challenge associated with estimating more wave-specific parameters, but differences among patient trajectories prevent attributing this pattern to wave number alone.

The dependence of conversion estimates on mortality assumptions also affects their biological interpretation. Using malariatherapy records, Eichner et al. reported substantial variation in conversion probabilities among patients and successive asexual waves, with an estimated average production of approximately one gametocyte per 156 asexual parasites [10]. Our fitted probabilities likewise span several orders of magnitude, including values below 10^−4^ and values exceeding 0.1 for some waves (Fig 5). However, the differences across mortality formulations and the persistent practical non-identifiability of some conversion parameters indicate that variation among fitted probabilities cannot automatically be attributed to changes in sexual commitment. A near-zero estimate does not by itself establish an absence of gametocyte production during that wave, and a positive estimate does not establish that its magnitude is precisely determined. This distinction matters biologically because interpreting wave-specific differences as changes in investment in transmission requires separating variation in conversion from uncertainty about gametocyte survival. Our findings do not exclude biological variation in sexual commitment, but limit the extent to which that variation can be inferred from these observations alone.

Additional information about early sexual stages could help distinguish conversion from subsequent survival. Comparison with experimental measurements nevertheless requires attention to the biological quantity being estimated. The probabilities inferred here describe conversion from asexual parasites to circulating gametocytes within a model that accounts for maturation and survival, and should therefore not be equated directly with measurements of early sexual conversion. Portugaliza et al. developed an experimental method to quantify sexual conversion early in gametocyte development [8]. Such measurements provide complementary information before the appearance of mature circulating gametocytes. Combining early-stage measurements with longitudinal observations of mature gametocytes could help distinguish changes in production from changes in survival, although these assays do not directly validate estimates from the historical patient records analyzed here.

Although these limitations constrain the interpretation of individual conversion probabilities, final cumulative infectiousness remained relatively close to the patient-specific reference predictions across the evaluated observational error levels (Fig 6). The normalized distributions generally widened with increasing error and shifted downward, showing that the predictions were not unaffected by observational uncertainty. Nevertheless, variability in this output remained comparatively limited even when individual parameters failed the ARE criterion. Within-host models have previously been used to connect gametocyte dynamics to transmission potential [19, 12]. Our findings emphasize that uncertainty should be assessed for the particular output of interest rather than inferred solely from parameter identifiability. One possible contributor to the observed stability is the saturating density–infectivity relationship used here, under which differences in predicted gametocyte density need not produce proportional differences in mosquito infection probability. This explanation remains a possible mechanism rather than a demonstrated explanation of the predicted uncertainty. Furthermore, stability across simulations does not establish predictive accuracy against independent mosquito-feeding observations or robustness to alternative density–infectivity relationships.

Our comparisons between model adaptations focused on practical parameter recovery after fixing mortality parameters or removing mortality components, under the assumption that the resulting formulations were structurally identifiable. This property was not independently established for each adaptation, so the Monte Carlo results do not by themselves exclude structural sources of non-identifiability. Separate structural analyses would strengthen these comparisons because structural and practical identifiability address distinct limitations in parameter estimation [21, 22].

A further limitation is that observational error was introduced only into the circulating gametocyte observations, while the observed and interpolated asexual parasite densities were held fixed. The Monte Carlo results therefore describe parameter recovery conditional on a specified asexual trajectory and do not include uncertainty in this model input. Because asexual parasite density determines gametocyte production and contributes to the asexual-dependent mortality term, perturbing both data streams could alter the resulting parameter errors and identifiability classifications. Whether this would increase or decrease the discrepancies between the two methods requires additional analysis. A useful next step would be to test whether the Monte Carlo identifiability classifications remain consistent under alternative observation error models that more closely reflect how microscopy measurement error varies with gametocyte density.

The analysis of four historical patient records limits generalization to other infections and model structures. Eichner et al. [10] reported limited patient-level parameter estimates, making it difficult to assess how widely practical non-identifiability affects earlier estimates of gametocyte conversion and mortality. Reporting patient-level estimates alongside their uncertainty would help clarify which biological conclusions are supported by the historical malariatherapy data. Future work could extend these comparisons to additional patients and investigate which measurements most effectively distinguish conversion from survival. Profile-likelihood methods can guide the selection of informative observations and support experimental design [24]. Combining such analyses with more direct measurements of sexual conversion could help determine whether the compensatory relationships identified here can be resolved.

These findings extend previous applications of within-host models by examining how reliably the available observations constrain parameter estimates. Eichner et al. estimated conversion probabilities, sequestration times, and gametocyte survival from malariatherapy records [10]. Our analysis shows that interpreting estimates from this framework also requires attention to practical identifiability. This distinction is consistent with the broader identifiability literature: agreement between model predictions and observations does not establish that individual parameters are precisely determined [24, 22]. Related limitations have been reported in other gametocyte models. For example, Cao et al. attributed substantial uncertainty in circulating gametocyte lifespan to the limited observation period in their study [12]. Together, these results emphasize that the information available about gametocyte production and survival depends on both the model formulation and the observations used for estimation.

Overall, this study shows that reliable interpretation of gametocyte conversion estimates requires more than a satisfactory fit to circulating parasite observations. Mortality assumptions and patient-specific data affected practical identifiability, and simplifying the model improved estimation without resolving every uncertain conversion rate. At the same time, final cumulative infectiousness was comparatively stable under the observational error levels considered. These findings support assessing uncertainty separately for individual biological parameters and transmission-related predictions, with model complexity and biological conclusions matched to the information available in the data.

## Data Availability

All data and code to replicate results are available from the authors upon request.

## Supporting information

**S1 Fig.**
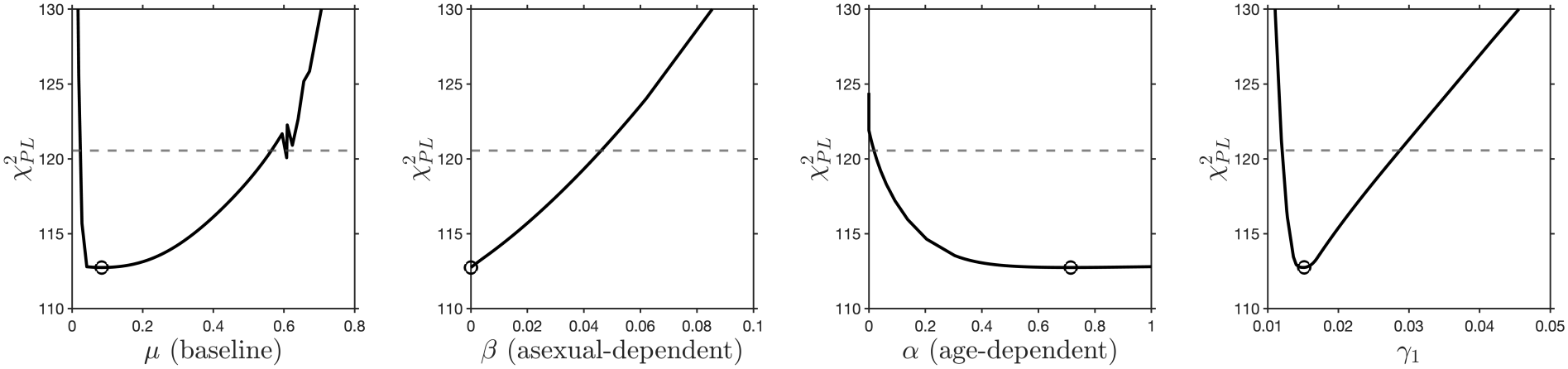
Patient G54. Profile likelihoods for the mortality parameters *µ, α*, and *β*, and the wave-specific conversion rate *γ*_1_ for patient G54.

**S2 Fig.**
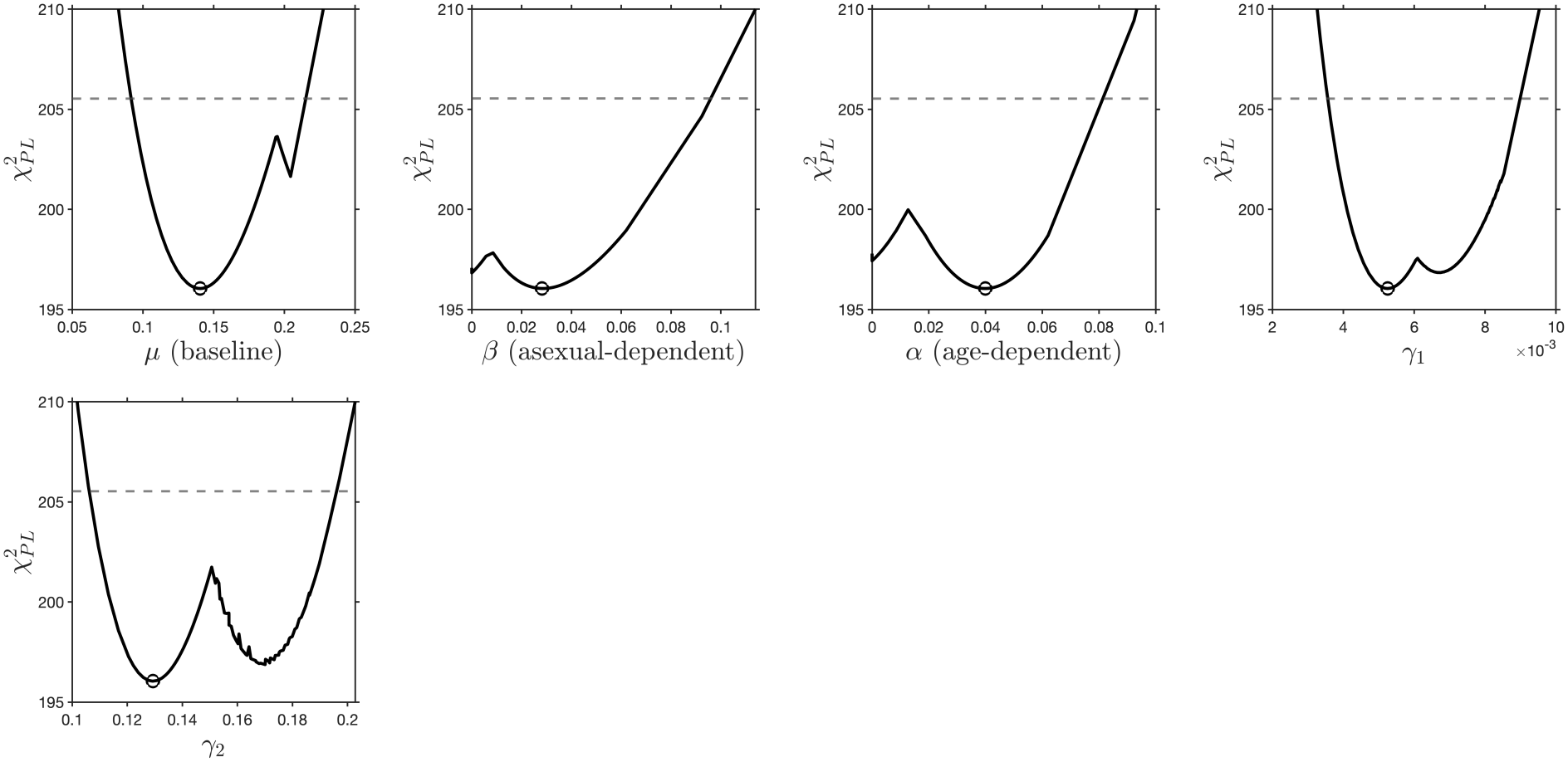
Patient S1050. Profile likelihoods for the mortality parameters *µ, α*, and *β*, and the wave-specific conversion rates *γ*_1_ and *γ*_2_ for patient S1050.

**S3 Fig.**
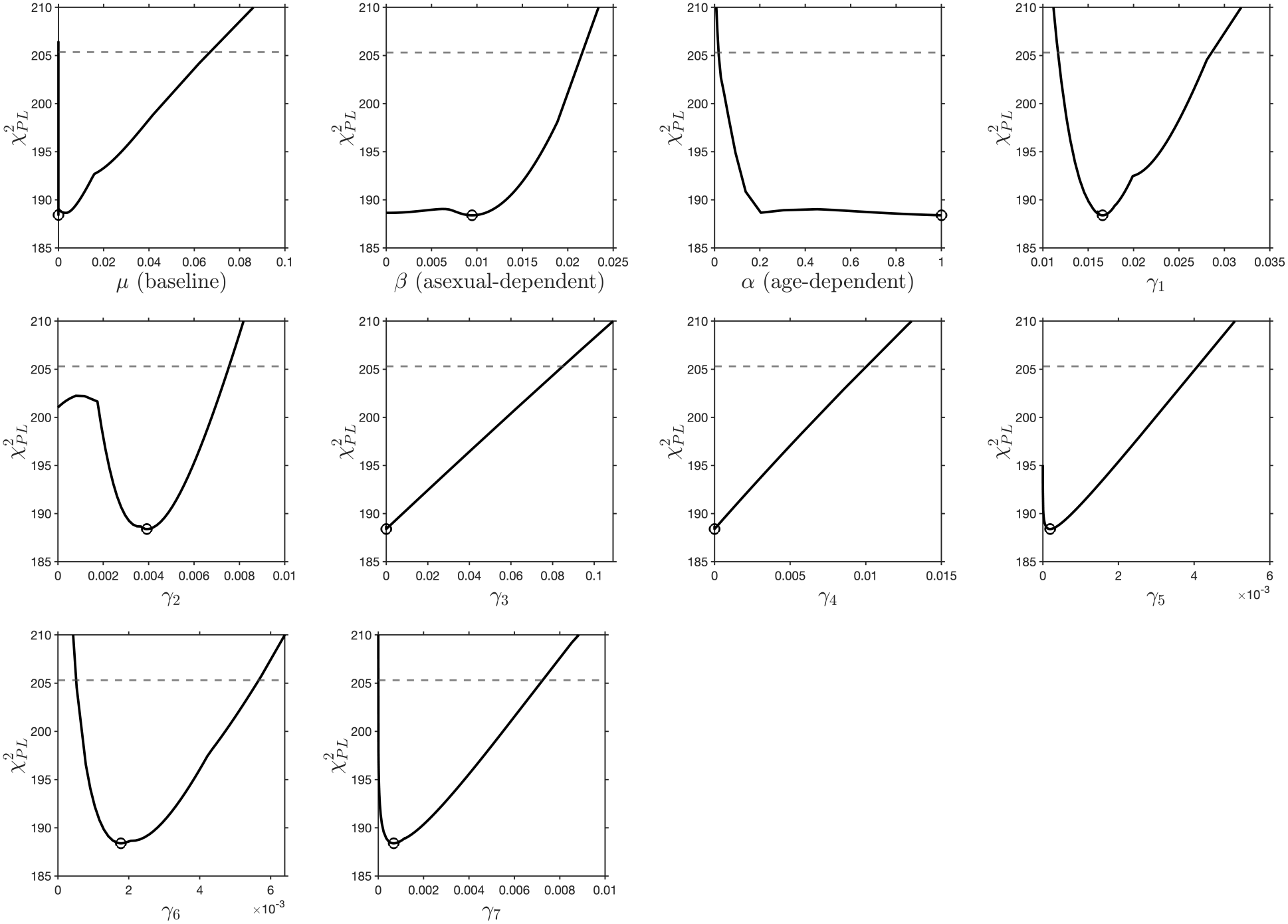
Patient G221. Profile likelihoods for the mortality parameters *µ, α*, and *β*, and the wave-specific conversion rates *γ*_1_, *γ*_2_, *γ*_3_, *γ*_4_, *γ*_5_, *γ*_6_ and *γ*_7_ for patient G221.

**S4 Fig.**
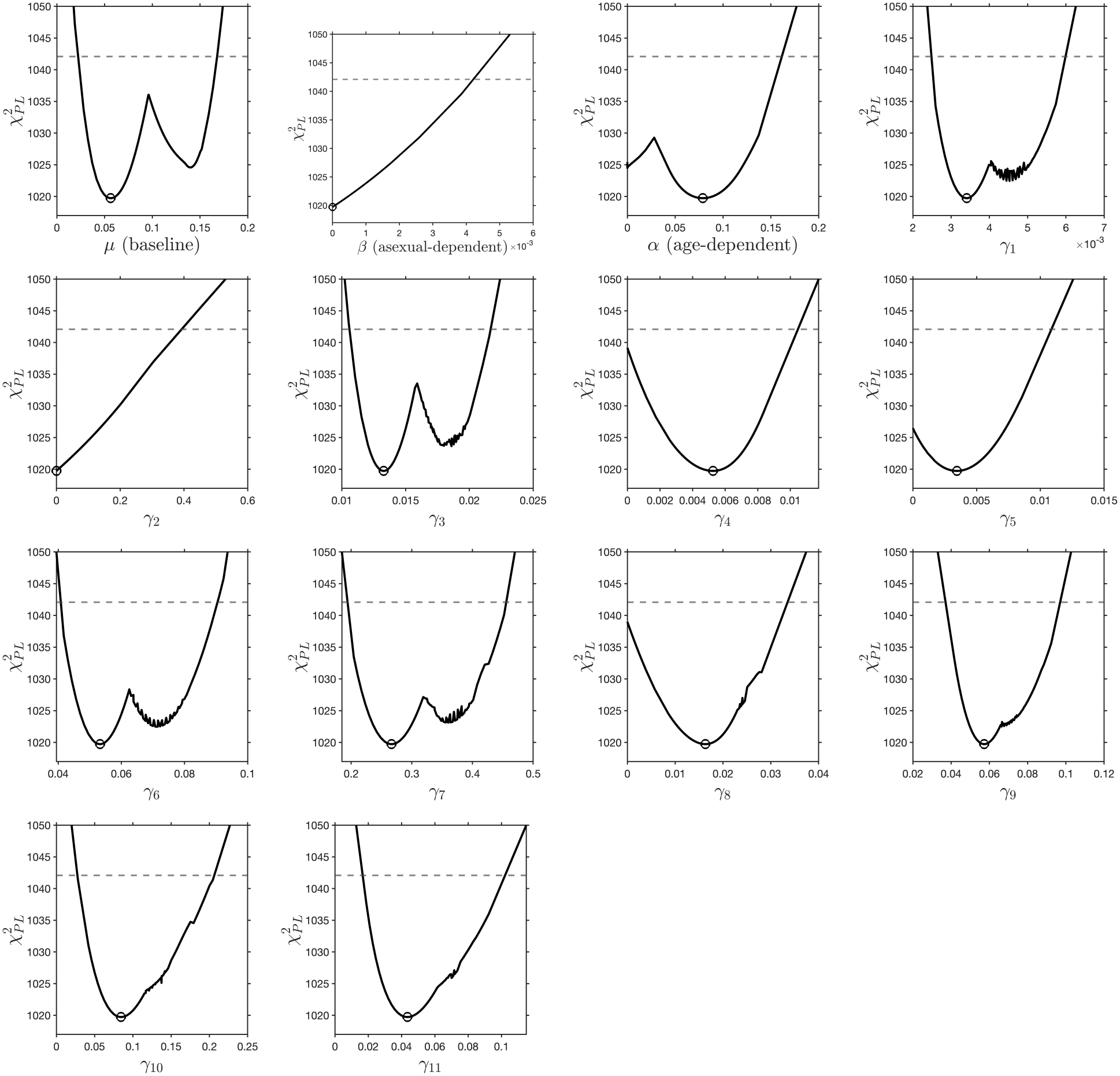
Patient 1204. Profile likelihoods for the mortality parameters *µ, α*, and *β*, and the wave-specific conversion rates *γ*_1_, *γ*_2_, *γ*_3_, *γ*_4_, *γ*_5_, *γ*_6_, *γ*_7_, *γ*_8_, *γ*_9_, *γ*_10_ and *γ*_11_ for patient S1204.

**S1 Table.** Average relative error in estimates of the natural mortality rate *µ*. The table reports the average relative error (ARE) for each patient across the six observational noise levels (0%, 1%, 5%, 10%, 20%, and 30%) used in the Monte Carlo simulations.

| **Patient** | **0%** | **1%** | **5%** | **10%** | **20%** | **30%** |
|---|---|---|---|---|---|---|
| **G 54** | 0 | 0.0680 | 0.1980 | 0.2795 | 0.3721 | 0.3830 |
| **S 1050** | 0 | 0.0061 | 0.0312 | 0.0616 | 0.1323 | 0.2276 |
| **G 221** | 4.07 × 10<sup>−10</sup> | 0.0119 | 0.0512 | 0.1292 | 0.2349 | 0.3260 |
| **S 1204** | 0 | 0.0064 | 0.0324 | 0.0675 | 0.1870 | 0.3449 |

**S2 Table.**
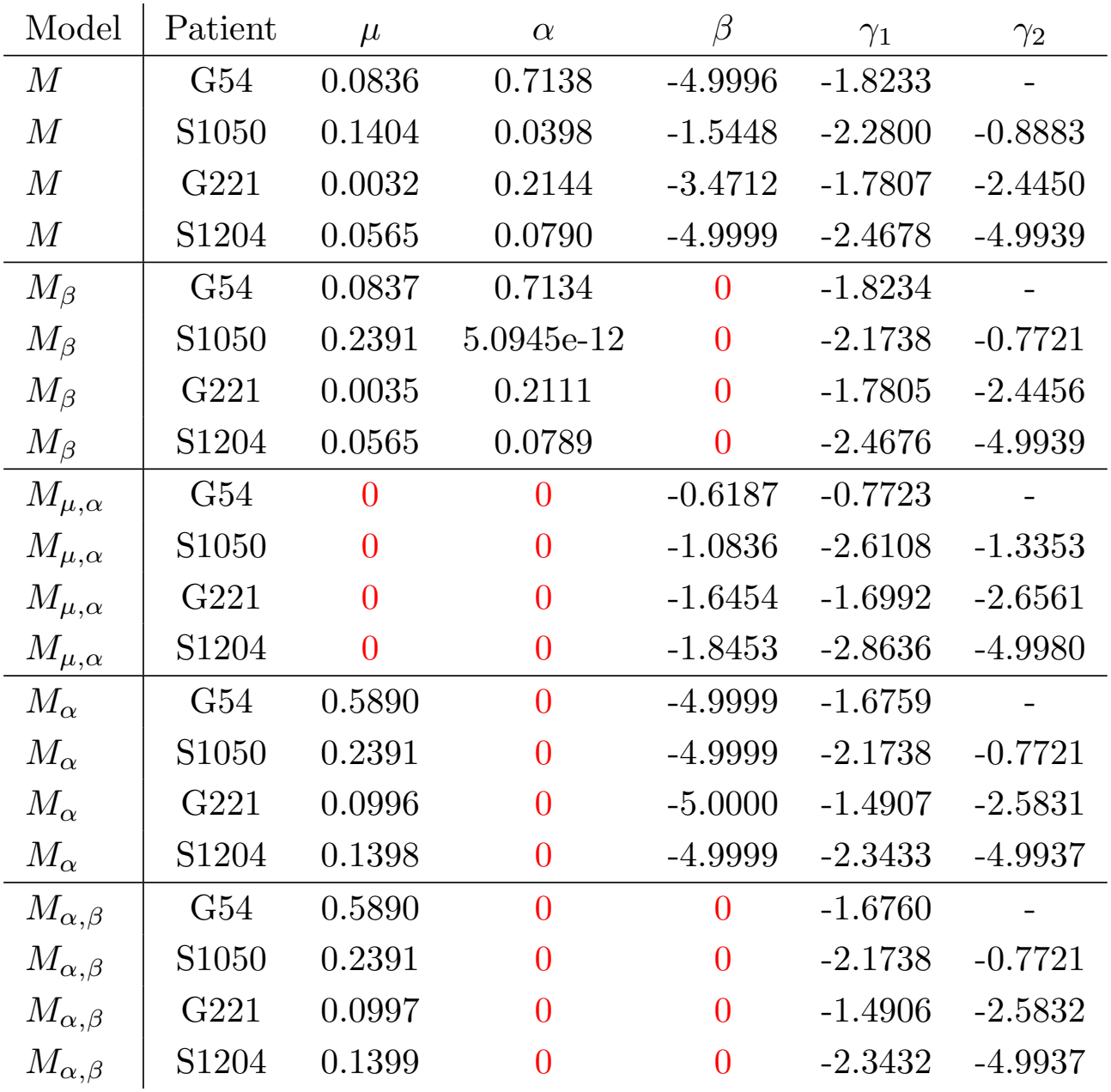
Maximum likelihood estimates of mortality parameters and the first two wave-specific conversion rates. Estimates were obtained by maximizing the Poisson likelihood for each patient and model. The mortality parameters *µ* and *α* are reported on their original scales. The fitted values of *β, γ*_1_, and *γ*_2_ are reported on a log_10_ scale. Red zeros denote parameters fixed at zero on their original scales. A dash indicates that the corresponding wave was absent for that patient.

**S3 Table.** Maximum likelihood estimates of conversion rates for waves 3–11. This table extends Table S2 Table for patients G221 and S1204, who had seven and eleven waves, respectively. Estimates are reported on a log_10_ scale. A dash indicates that the corresponding wave was absent for that patient.

| Model | Patient | *γ*<sub>3</sub> | *γ*<sub>4</sub> | *γ*<sub>5</sub> | *γ*<sub>6</sub> | *γ*<sub>7</sub> | *γ*<sub>8</sub> | *γ*<sub>9</sub> | *γ*<sub>10</sub> | *γ*<sub>11</sub> |
|---|---|---|---|---|---|---|---|---|---|---|
| *M* | G221 | -4.9997 | -5.0000 | -3.7173 | -2.6807 | -3.0967 | - | - | - | - |
| *M* | S1204 | -1.8768 | -2.2795 | -2.4627 | -1.2737 | -0.5739 | -1.7873 | -1.2419 | -1.0729 | -1.3615 |
| *M<sub>β</sub>* | G221 | -4.9997 | -5.0000 | -3.7171 | -2.6782 | -3.0942 | - | - | - | - |
| *M<sub>β</sub>* | S1204 | -1.8769 | -2.2799 | -2.4624 | -1.2737 | -0.5739 | -1.7875 | -1.2419 | -1.0729 | -1.3613 |
| *M<sub>μ,α</sub>* | G221 | -4.9999 | -5.0000 | -5.0000 | -3.0703 | -5.0000 | - | - | - | - |
| *M<sub>μ,α</sub>* | S1204 | -1.7865 | -2.3233 | -2.9979 | -1.2702 | -0.4836 | -4.9997 | -1.4571 | -3.4510 | -4.9999 |
| *M<sub>α</sub>* | G221 | -4.9998 | -5.0000 | -5.0000 | -2.4408 | -2.8790 | - | - | - | - |
| *M<sub>α</sub>* | S1204 | -1.7407 | -2.2821 | -2.4418 | -1.1442 | -0.4445 | -1.7717 | -1.1785 | -0.9826 | -1.2993 |
| *M<sub>α,β</sub>* | G221 | -4.9998 | -5.0000 | -5.0000 | -2.4407 | -2.8788 | - | - | - | - |
| *M<sub>α,β</sub>* | S1204 | -1.7408 | -2.2825 | -2.4418 | -1.1442 | -0.4446 | -1.7718 | -1.1785 | -0.9826 | -1.2991 |

**S5 Fig.**
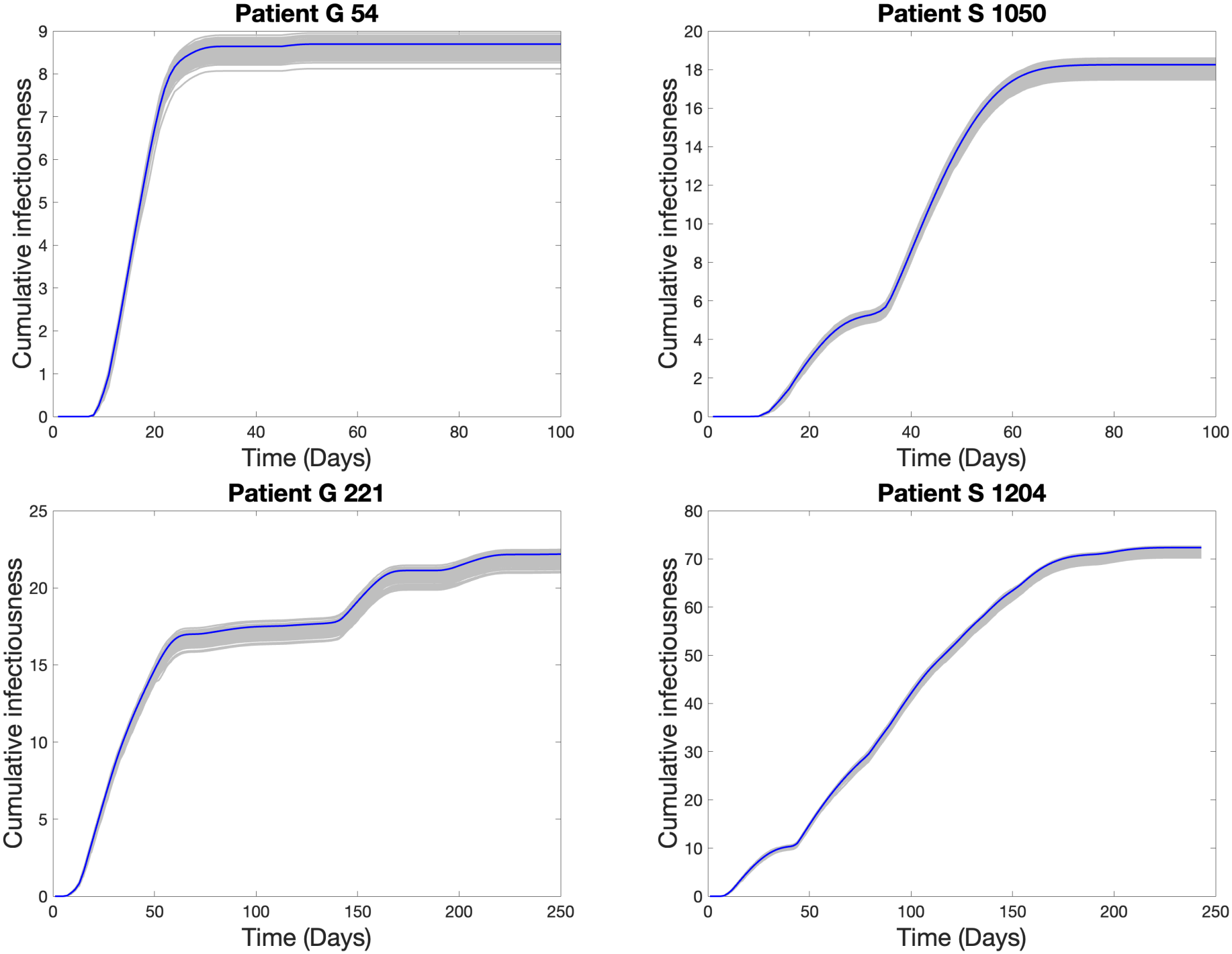
Cumulative infectiousness trajectories at 30% observational error. Model-predicted cumulative infectiousness over time for patients G54, S1050, G221, and S1204. The trajectories were obtained by refitting the model to 100 synthetic data sets per patient generated with 30% multiplicative Gaussian observation error. For each replicate, cumulative infectiousness at a given time was calculated by integrating the predicted probability of infecting a mosquito up to that time. The trajectories show how uncertainty in the fitted parameters propagates to cumulative infectiousness over the course of each infection.

**S6 Fig.**
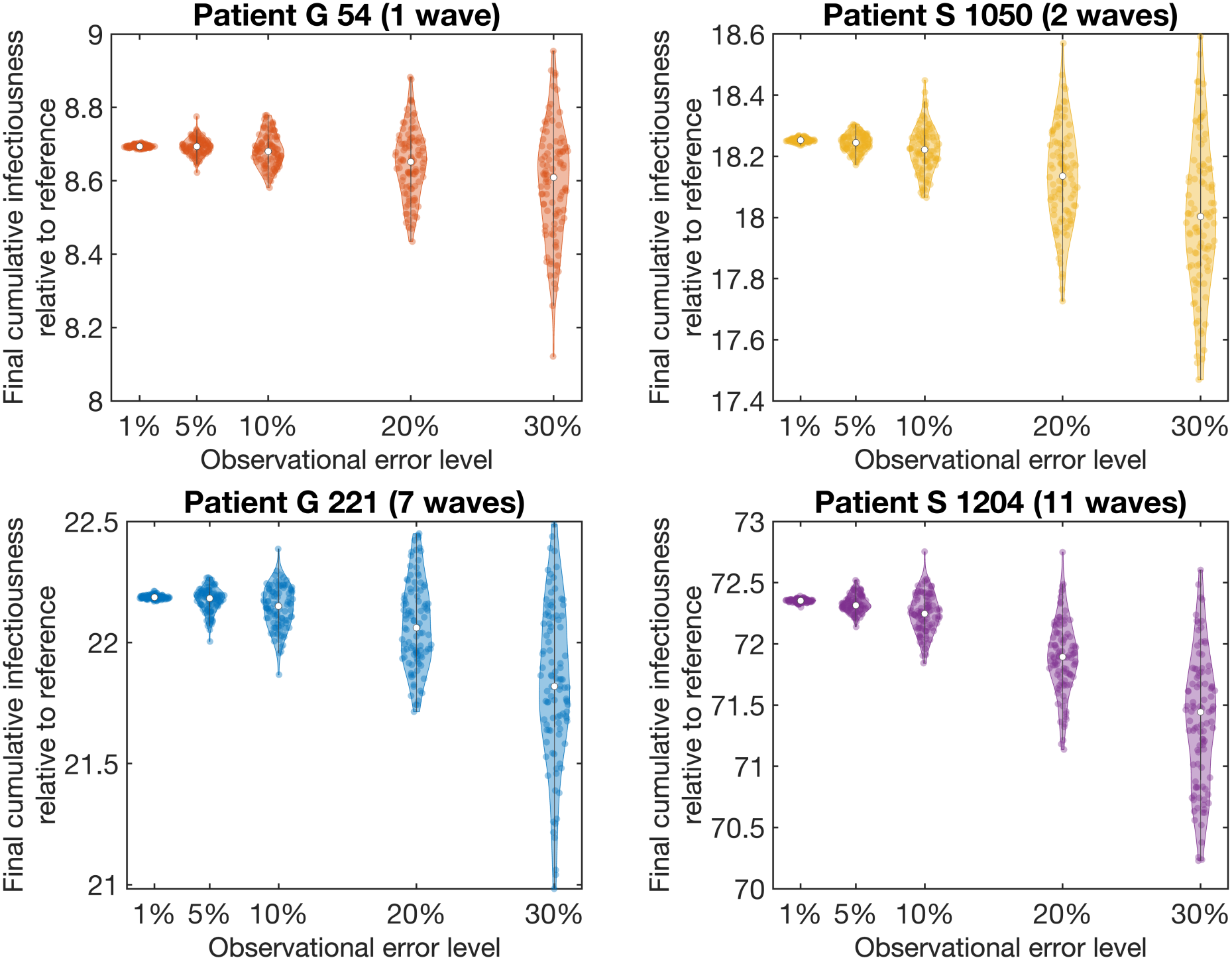
Final cumulative infectiousness on the original scale. Distributions of final cumulative infectiousness across the evaluated observational error levels for each patient. Each panel uses patient-specific vertical-axis limits to show how the distributions vary with observational error.

## Acknowledgments

We thank Anthony Krueger for his contributions during the initial stages of this project.

## Data and code availability

All data and code to replicate results are available from the authors upon request.

## Notes

### Competing Interest Statement

The authors have declared no competing interest.

### Author Declarations

The Cornell IRB office has determined that we do not require an IRB application for exemption in this instance, since we only utilize de-identified information from a dataset that has already been deemed ethical for retrospective analysis and used in decades of publications.

### Funding

- U.S. National Science Foundation: 2144680

